# Day-to-day symptom burden in Long COVID and its relation to measures of pain sensitivity, pain modulation, and objective sleep

**DOI:** 10.64898/2026.12.14.26370407

**Authors:** Valeska Kunisch, Richard Soler-Banchs, Larissa C. Engert, Rammy Dang, Jade Ayers, Surya Daniel, Jessie Wang, Maham Taj, Sarah Albrecht, Suzanne M. Bertisch, Jason H. Maley, Tamara G. Fong, Navil Sethna, Janet M. Mullington, Monika Haack

**Author notes:** Corresponding author: Monika Haack; Beth Israel Deaconess Medical Center, 330 Brookline Ave, Dana 779, Boston, MA 02215, USA. Co-first authors (Valeska Kunisch, Richard Soler-Banchs).

## Abstract

Chronic pain, poor sleep, and fatigue are debilitating symptoms in Long COVID (LC). Whether alterations in objective sleep and central pain modulation contribute to this burden remains unclear. This exploratory study investigated day-to-day symptom burden in LC compared to fully recovered and never-infected controls, and its relation to measures of objective sleep, pain sensitivity and modulation. Participants: N=31 with LC, N=8 with complete recovery from SARS-CoV-2 infection (No LC), N=31 with no infection (Never-Infected). Study design: Combined 14-day at-home and 1-day in-laboratory protocol to assess (1) day-to-day symptom burden, (2) pain sensitivity, central pain inhibition and facilitation, and (3) sleep by actigraphy and polysomnography (PSG). LC reported higher levels of pain, lower sleep quality and restfulness, and higher levels of fatigue compared to control (p<0.05). Pain sensitivity and central pain modulation were not compromised in LC (p>0.05). Actigraphy showed minimal group differences between LC and control. PSG revealed increased wakefulness and light sleep (N1), elevated deep sleep (N3), and reduced REM sleep in LC (p<0.05). Shorter PSG-derived sleep duration and frequent EEG arousals correlated with greater symptom burden (p<0.05 for pain, sleep quality, fatigue), while lower N3 and REM amounts were additionally associated with greater pain in LC (p<0.05). In conclusion, the consistently high day-to-day symptom burden in LC was not clearly reflected by measures of objective sleep or pain sensitivity/modulation. Despite this, associations between certain PSG sleep measures, particularly frequent EEG arousals, with symptom burden emphasize the need for further investigations into EEG-microstructures in LC using larger sample sizes.

## INTRODUCTION

As of April 2026, there have been a total of 779 million reported COVID-19 cases worldwide, according to the World Health Organization (WHO) (World Health Organization, 2025). About 10% of infected individuals develop long-term health problems that persist beyond 3 months after infection (Geng *et al*., 2025). Among the myriad of symptoms observed in Long COVID, **sleep problems** are often among the top 5 symptoms, with an average prevalence of 31% across studies (Premraj *et al*., 2022). A diverse range of sleep problems has been reported, including symptoms of insomnia and non-restful sleep as one of the most common sleep problems (Davis *et al*., 2021; Moura *et al*., 2022), hypersomnia (Moura *et al*., 2022), breathing-related disorders (Coelho *et al*., 2024), circadian rhythm disorders (Coelho *et al*., 2024), REM behavior disorders (Coelho *et al*., 2024), and restless legs syndrome (Weinstock and Elliott, 1998). Another highly common symptom is **pain**, with an average prevalence of 32% across studies (Davis *et al*., 2021; Fernández-de-Las-Peñas *et al*., 2024; Groff *et al*., 2021; Soares *et al*., 2021). As for sleep problems, a diverse range of pain problems have been reported, including localized pain (chest, headache, low back, neck) and non-localized, widespread pain (Davis *et al*., 2021; Soares *et al*., 2021). Widespread pain, as well as muscle and joint pain are the most commonly reported pain symptoms one year after infection (Kerzhner *et al*., 2024).

Sleep disturbance, pain, and fatigue are highly interconnected. Sleep disturbance is a significant driver of fatigue, exacerbates pain, and predisposes to a broad range of chronic pain-involving disorders, such as widespread and musculoskeletal pain disorders, headache disorders, autoimmune disorders, and chronic infectious diseases (Afolalu *et al*., 2018; Ananthakrishnan, 2015; Irwin *et al*., 2012; Kok *et al*., 2016; Sivertsen *et al*., 2014). Several objective sleep characteristics – assessed with wearable sleep monitors or polysomnography (PSG) – have been linked to the subjective experience of pain, poor sleep, and/or fatigue. These include standard sleep metrics of sleep duration, sleep disruption, irregularity of sleep, amounts and distribution of light and deep sleep stages (Besedovsky *et al*., 2022; Irwin *et al*., 2023), with many more sleep characteristics to be discovered (Kim *et al*., 2025). With respect to mechanisms, multiple physiological pathways underlie the interconnection among poor sleep, pain, and fatigue (Haack *et al*., 2020). Among them are the descending pain-modulatory pathways (Haack and Sethna, 2025) which can inhibit or facilitate incoming nociceptive information before the sensation is perceived (Ossipov *et al*., 2010). Dysfunctions in these pathways can be caused by sleep disturbance (Eichhorn *et al*., 2018; Haack *et al*., 2023; Iacovides *et al*., 2017; Rouhi *et al*., 2023; Smith *et al*., 2007), as assessed by either behavioral testing paradigms or fMRI (Kaplan *et al*., 2024; Yarnitsky *et al*., 2015), and have been reported in various chronic pain conditions (Ossipov *et al*., 2014). Post-viral syndromes, such as those observed after infections including SARS-CoV-2, Epstein–Barr virus, and influenza, often present with overlapping features of pain and sleep disturbance (Tackey *et al*., 2023). These syndromes highlight how viral triggers can initiate or exacerbate chronic pain-related pathophysiology by driving persistent immune activation and disrupted neurobiological homeostasis. In LC, it is not known whether symptom burden is associated by abnormalities in pain sensitivity, central pain modulation, and/or objective sleep. This knowledge could help to identify and target factors that contribute to symptom burden. This is important because current treatment approaches that effectively and safely control symptoms of pain, poor sleep, and fatigue in LC are limited.

The goal of this investigation was to characterize day-to-day symptom burden in LC and its relation to experimental measures of pain sensitivity and central pain modulation, as well as objective actigraphy- and PSG-based measures of sleep. We hypothesized that greater day-to-day symptom burden in LC is associated with greater sensitivity to evoked pain, greater deficits in central descending pain-modulatory pathways, and objective indicators of sleep disturbance.

## METHODS

### Participants

This study was approved by the Institutional Review Board for Research Involving Human Subjects at the Beth Israel Deaconess Medical Center (BIDMC) in Boston, MA (IRB protocol no. 2022P000257) and registered at clinicaltrials.gov (NCT05606211). All participants gave written informed consent. Reported here is the analysis of the primary outcomes of this study, including day-to-day ratings of symptom burden, experimental measures of pain sensitivity and central pain modulation, and objective sleep measures derived from actigraphy and PSG.

Patients with Long COVID (**LC**) were identified following clinical evaluation at the BIDMC Critical Illness & COVID-19 Survivorship Program and referred to the study. A clinical diagnosis of Long COVID was made based on a confirmed or probable SARS-CoV-2 infection following which the patient did not return to baseline health, and alternative diagnoses did not explain symptoms after appropriate diagnostic evaluation. Symptoms were consistent with the Long COVID syndrome, as characterized by debilitating fatigue, orthostatic intolerance, pain, shortness of breath and/or cognitive impairment, among other symptoms (ICD-10-CM coding for ‘Post COVID-19 condition, unspecified’ [U09.9]). Participants with LC and those with full recovery following SARS-CoV-2 infection (**No LC**) were further recruited through community and online advertisements. All interested participants were invited to a remote screening visit using a HIPAA-compliant platform, in order to provide detailed information, obtain consent for study participation, and complete screening questionnaires via the REDCap. Before the study started, participants also had a remote visit with the study physician to evaluate the presence of LC or absence of LC. Participants were then scheduled for the experimental part of the study, i.e., 2-week at-home monitoring followed by a 1-day in-laboratory stay. The study was conducted between October 2022 and March 2024. General inclusion criteria were females and males ≥18 years of age, and a history of SARS-CoV-2 infection. The specific inclusion criterion for the LC group was a clinical diagnosis of Long COVID (ICD-10-CM U09.9) as determined by the study physician. Exclusion criteria included having a history of chronic pain conditions prior to SARS-CoV-2 infection and being currently pregnant or lactating.

Groups of LC and No LC were further compared to a group of age-matched never-infected individuals (**Never-Infected**). This historical control group underwent the same procedures, i.e., a 2-week at-home monitoring phase and an in-laboratory phase for PSG and quantitative somatosensory testing (QST). These procedures were part of a larger study on the effects of inflammatory resolution physiology on experimental sleep restriction in healthy individuals (NCT03377543). Study runs included in the present analysis were conducted between September 2018 and March 2022. Inclusion criteria for this study were females and males between 18 and 65 years of age, no history of medical or sleep disorders, average sleep duration >6.5 hours/night, habitual bedtime within one hour of study bedtime of 11 pm, no history of SARS-CoV-2 infection, not on medication except hormonal contraceptives, blood chemistry in the normal range, not pregnant or lactating.

### Study protocol

LC and No LC participants underwent a study protocol consisting of a 2-week at-home monitoring phase followed by a 1-day in-laboratory visit (**Figure 1**). During the at-home phase, participants were asked to complete an electronic diary every morning, to capture sleep and pain metrics (see the following sections for details). Participants were then admitted to the Clinical Research Center (CRC) at BIDMC for a 1-day (24-hour) visit, during which they had an overnight sleep recording, a blood draw in the morning and two QST sessions in the late morning and early afternoon of the next day. Participants were asked to complete various electronic questionnaires related to symptomatology, sleep health, and pain during their visit. Participants stayed in a private room in the CRC, with ambient room temperature adjusted to their comfort levels. Participants followed their habitual bedtimes. All meals (lunch, dinner, evening snack, and breakfast) were prepared and served by the CRC research kitchen. Participants were asked to refrain from food and fluid intake for 1 hour before QST. There were no restrictions on food items or beverages, except for the consumption of alcoholic beverages.

**Figure 1:**
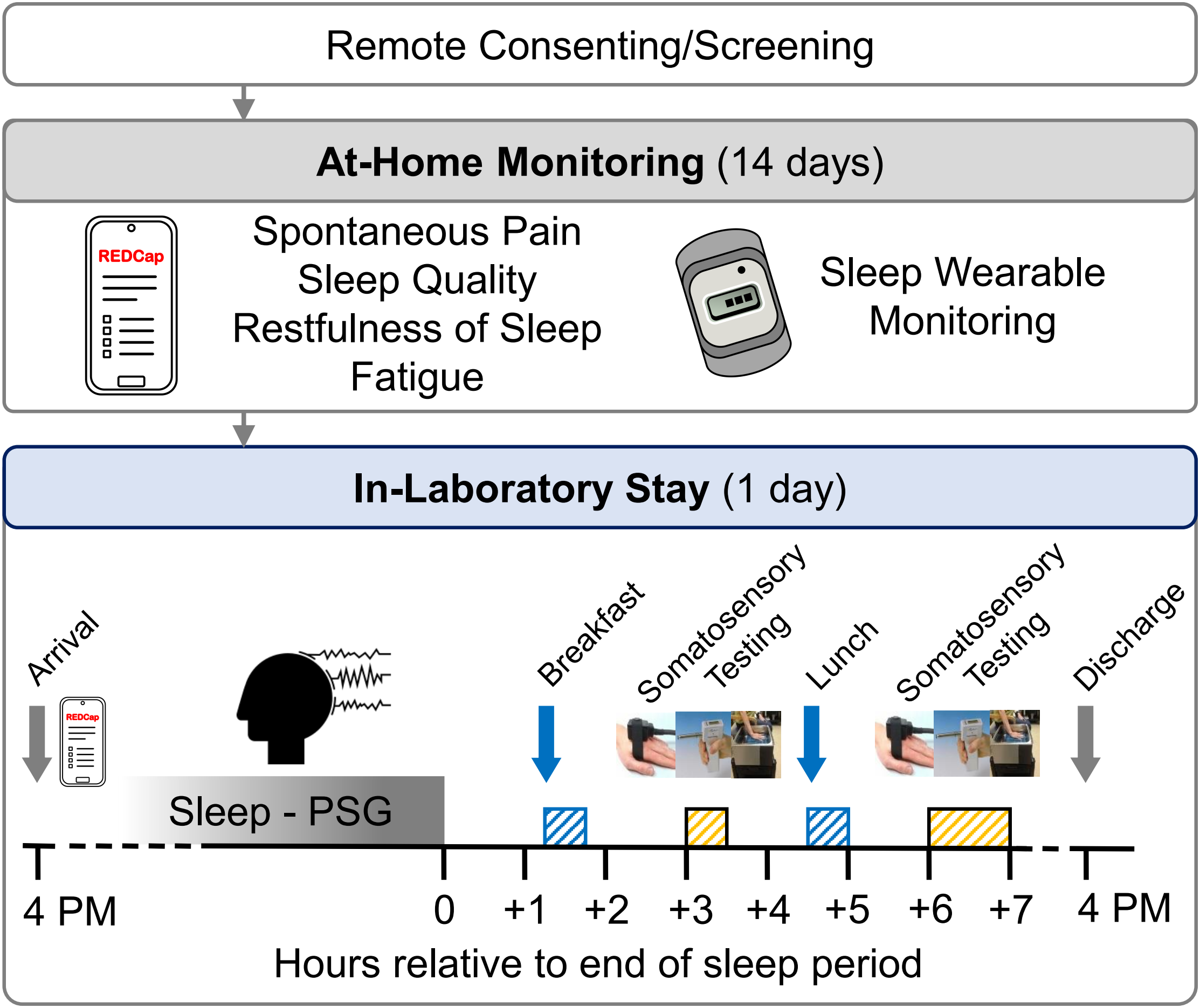
Study Design.

The historical control group, i.e., participants who have not been infected with SARS-CoV-2 (Never-Infected group), was assembled from a study that used the same study procedures: 2-week sleep/pain diary monitoring, actigraphy, PSG, and QST. Differences between studies existed in the timing of procedures, such that the in-laboratory PSG recording was obtained before the collection of the at-home diary and in-laboratory QST in the Never-Infected group. In contrast, the sequence of procedures in the LC and No LC groups was a 2-week at-home diary, in-laboratory PSG, followed by in-laboratory QST. With respect to the in-laboratory PSG overnight, the group of Never-Infected had a standardized bedtime of 11pm to 7am (of note, a habitual bedtime within 1 hour of 11pm was an eligibility criterion), while the in-laboratory bedtime in the groups of LC and No LC was matched to the habitual bedtime.

### Sleep assessment

#### Questionnaires (in-laboratory)

The following questionnaires were obtained in groups of LC and No LC: Insomnia Severity Index (ISI) (Morin *et al*., 2011), Epworth Sleepiness Scale, assessing excessive daytime sleepiness/hypersomnia (Johns, 1992), PROMIS Sleep Disturbance Short Form 8a v1.0 and PROMIS Neuro-QoL Fatigue Short Form v1.0 (U. S. Department of Health and Human Services).

#### Sleep diary (at-home)

The diary was administered once in the morning over a 2-week period using the REDCap platform. Information obtained followed the consensus sleep diary for insomnia (Carney *et al*., 2012). Sleep metrics included total sleep duration (TST), sleep onset latency (SOL), wake after sleep onset (WASO), number of awakenings, sleep quality (How well would you rate the quality of your sleep? – 1 [very poor] to 5 [very good]), and sleep restfulness (How rested or refreshed did you feel when you woke-up for the day? – 1 [not at all rested] to 5 [very well rested]). The diary also obtained overall fatigue the day before (Overall, how would you rate your fatigue yesterday? – 0 [no fatigue] to 10 [excessive fatigue]). Ratings were analyzed following aggregation across the 2-week monitoring period.

#### Actigraphy (at-home)

The wrist-worn device (Actiwatch Spectrum Plus or Spectrum PRO, Philips Respironics) is equipped with an accelerometer. It estimates standard sleep metrics, TST, SOL, WASO, sleep efficiency (SE), and sleep fragmentation index. Analysis was based on the Actiware 6.1.3 algorithm, followed by visual inspection using a standardized lab-based scoring protocol adapted from (Patel *et al*., 2015). The sleep regularity index (SRI) was further calculated to explore regularity of sleep-wake status across the 2-week at-home monitoring period, using calculations adapted from an open-source implementation (Phillips *et al*., 2017). Briefly, the SRI index reflects the percentage probability of an individual being in the same state (asleep vs. awake) at any two time-points 24 h apart within the bedtime period, averaged across all bedtime periods of the 2-week monitoring period. The sleep regularity index (SRI) was calculated using the dplyr, lubridate, and hms R packages (dplyr version 1.1.4 (Wickham *et al*., 2014); lubridate version 1.9.3 (Grolemund and Wickham, 2011); hms version 1.1.3 (Müller, 2016)). A score of 100 indicates the highest SRI, with sleep and wake occurring at the same times each day during the bedtime periods, whereas 0 represents the lowest score with maximum day-to-day variability.

#### Polysomnography (PSG)

Overnight PSG was obtained in the CRC using the Natus SleepWorks 9 system with Natus Embla Amplifier Systems (SDx Amplifier system with up to 38 channels [20 AC, ref & bipolar]). PSG instrumentation included continuous recordings of EEG, EOG, EMG, ECG, oximetry, and respiratory signals following the most recent guidelines of the American Academy of Sleep Medicine. Standard EEG sleep metrics calculations included TST, SOL, WASO, minutes and percentage of sleep stages (N1, N2, N3, REM), and EEG arousals, including EEG awakenings per hour (>15 sec in duration, awakening index), and EEG microarousals per hour (>3 and <15 sec in duration, EEG arousal index). To explore the temporal distribution of N3 and REM across the night, the sleep period of each participant was divided into quartiles. For each quartile, N3 and REM percentages were compared between groups.

### Pain assessment (at-home): Pain diary

Administered together with the sleep diary once in the morning over 2 weeks using the REDCap platform. Information obtained was overall pain, assessed through the following daily question: Overall, how would you rate your pain yesterday? – 0 [no pain] to 10 [worst pain]. If pain intensity was rated >0, participants were asked to indicate the location of pain, including widespread body pain, muscle pain, joint pain, headache, stomach pain, back pain, and other pain.

### Pain assessment (in-laboratory): Quantitative somatosensory testing (QST)

QST was used to assess the functional status of various somatosensory modalities of pressure, cold, and heat. Responses to evoked pain stimuli were applied to quantify the degree of hyperalgesia and central pain modulatory capacity. The same experimenter on the team administered the testing battery in all groups. Throughout the testing session, participants remained in a seated position in a comfortable chair in a private room.

### QST Session 1 (late morning): Allodynia, pain threshold, and tolerance

#### Warmth detection threshold (WDT)

WDT (5min) was assessed using a precise, computer-controlled thermode (Somatosensory Analyzer, Medoc, Minneapolis, MS) to generate and record responses to thermal stimuli. The thermode was attached to the palm with a Velcro strap. From a baseline temperature of 32°C, the thermode was then heated at a rate of 0.5°C/sec. The participant was instructed to click a computer mouse with the free hand, as soon as warmth was detected. Measures were obtained four times to improve accuracy. The inter-stimulus interval was 15 sec and an average was used for further analysis.

#### Pain sensitivity: Heat pain threshold (HPT)

HPT (8 min) was assessed using a thermode as described above for WDT. The participant was instructed to click a computer mouse with the free hand, as soon as heat pain was perceived. Measures were obtained four times to improve accuracy. The inter-stimulus interval was 15 sec and an average was used for further analysis.

#### Pain sensitivity: Pressure pain threshold (PPT)

PPT (8 min) was obtained using an electronic pressure algometer (Somedic Sales AB, Hörby, Sweden), and assessed at the posterior neck and the trapezius muscle. Participants were instructed to press a control button when they first felt pain. Measures were obtained four times to improve accuracy. The inter-stimulus interval was 15 sec and an average was used for further analysis.

#### Cold pain tolerance: Cold pressor test (CPT)

CPT (6 min) required the immersion of the hand in a cold-water bath (Techne water bath, Bibby Scientific US, Burlington, NJ) maintained at 9°C. Participants were instructed to leave their hands in the water bath until the pain became unbearable. Maximum immersion time was 3 min. Pain intensity was rated every 10 seconds during the hand immersion. This test was performed in LC and No LC.

### QST Session 2 (early afternoon): Central pain modulation

#### Temporal summation (TS) of pain

TS of pain (15 min) assesses the CNS’s capacity to facilitate pain, and is frequently used as an indicator of central sensitization. TS was assessed using the Somatosensory Analyzer (Medoc, Minneapolis, MS). Four sequences each consisting of ten brief consecutive heat pulses were applied via a thermode to the volar forearm. Following a training trial with a pulse temperature of 42°C, the pulse temperature was then increased to 48°C. Depending on whether a participant could tolerate the heat-pulse sequence at the target temperature, the pulse temperature was increased or decreased by 1.5°C, i.e., to 49.5°C or to 46.5°C, respectively. The maximal pulse temperature tested was 51°C. During each sequence, participants were prompted to rate the pain intensity of the 1st, 4th, 7th, and 10th thermal pulse using VAS. Pain ratings for the LC and No LC groups were collected on paper, while those for the Never-Infected historical control group were collected electronically via the Qualtrics platform. The reason for presenting VAS on paper in groups of LC and No LC was concerns among LC patients about difficulties performing the task on a computer screen. TS was calculated as the area under the curve (AUC) of all pulse intensity ratings. The analysis was performed at a *standardized temperature of 48°C* and at the *highest tolerable temperature* for each participant, and compared across groups of LC, No LC, and Never-Infected. The thermode delivering the heat pulses was systematically moved from distal to proximal sites along the C8-T1 dermatomes of the forearm to prevent sensitization from stimulation of the same body site.

#### Conditioned pain modulation (CPM)

CPM (50 min) assesses the capacity of the CNS to inhibit pain. CPM was assessed using two protocols: a standard and a lab-specific protocol. There was a 10-min-long rest period between all CPM trials, following practice recommendations (Yarnitsky *et al*., 2010).

**(1) Standard CPM protocol** follows recommendations of the QST community (Yarnitsky *et al*., 2015). For this protocol, the *test stimulus* was a pressure pain stimulus applied via an algometer to the middle phalanx of the middle and index fingers. The pressure amount was individually tailored to a pain intensity score of 40 out of 100 units, as determined by pre-test trials. The immersion of the hand in a painful cold-water bath (9°C, Techne water bath) was the *conditioning pain stimulus* intended to activate the pain-inhibitory circuits. Two CPM trials were performed in randomized order, one trial using a cold-water bath (9°C) and one baseline trial without a water bath. For each cold-water bath trial, the participant’s hand was first submerged in the water bath for 120 sec (or until pain tolerance was reached). Immediately after hand removal from the cold-water bath, pressure pain was applied to the contralateral fingers for 5 seconds, and the participant was prompted to indicate the pain intensity on the VAS. There was a 15-minute rest period between all trials. The standard CPM protocol was assessed in the LC and No LC groups.
**(2) A lab-specific CPM protocol** was developed for previous sleep studies (Haack *et al*., 2012; Haack *et al*., 2023). In this protocol, the *conditioning stimulus* was immersion of the foot in painfully cold water at 9°C, and the *test stimulus* was a sequence of 10 heat pulses at the highest tolerable temperature applied to the contralateral arm (as described under TS). The foot was first immersed in the cold-water bath (*conditioning stimulus*) for 120 sec (or until pain tolerance was reached). Shortly after removing the foot from the cold-water bath, the heat-pulse sequence (*test stimulus*) was applied to the forearm and the participant was prompted to rate the pain intensity of the 1st, 4th, 7th, and 10th heat pulses using a VAS. This protocol was also assessed in the Never-Infected historical control group, with the difference that the conditioning stimulus was immersion of the foot in a painfully hot water bath at 47°C, rather than a painfully cold water bath at 9°C as used in the LC and No LC groups. The thermode delivering the heat pulses was systematically moved from distal to proximal sites along the C8-T1 dermatomes of the forearm to prevent sensitization from stimulation of the same body site.

For both CPM paradigms (Standard and Lab-specific), CPM magnitude was calculated by subtracting ratings under the test stimulus from ratings under the conditioning stimulus. Lower values indicate more efficient pain inhibition.

### Assessment of comorbidities, medications, and mental health

Past and current comorbidities were assessed with a survey developed for the ‘Researching COVID to Enhance Recovery initiative (also known as RECOVER), and obtained for groups of LC and No LC. Questionnaires administered to all three groups (LC, No LC, Never-Infected) were Generalized Anxiety Disorder questionnaire (GAD-7) (Spitzer *et al*., 2006) and the Patient Health Questionnaire to screen for and assess the severity of depression (PHQ-8) (Kroenke *et al*., 2001). Medication intake was obtained through medication reconciliation by the CRC nursing staff during the in-laboratory stay.

### Statistical analysis

The main analysis employed generalized linear mixed models (GLMM, SPSS 28) with group (LC, No LC, Never-Infected) as fixed factor, sex as a fixed factor, and age as a covariate. Because of the unbalanced sex distribution in the No LC group, sex effects were further explored by only including groups of LC and Never-Infected into the analysis. Robust estimation was used in order to protect against potential violations of model assumptions, i.e., homogeneity and normal distribution. Homogeneity of variances and normality were assessed by plotting residuals against predicted values and by plotting histograms of residuals, respectively. A significant group effect was considered appropriate for follow-up with pairwise comparisons between the three groups. Data are presented as estimated marginal means (EMMs) ± standard errors (SEMs). The level of significance was set to an alpha value of rejection of p<0.05 for all effects. Spearman’s ranked correlation coefficients and p-values were calculated in RStudio (data processed using the “tidyverse” package, and correlation computed using the “Hmisc” package). The correlation matrix was visualized using R packages “ComplexHeatmap” and “circlize”.

## RESULTS

### Participant characteristics

**Table 1** shows participant characteristics for the LC, No LC, and Never-Infected groups. There were no significant differences in age, BMI, ethnicity and race. There was a difference in the female-male ratio with a larger ratio in the No LC and LC group compared to the Never-Infected group. **Supplementary Tables S1, S2, and S3** provide additional information on pre-existing and new-onset health conditions following SARS-CoV-2 infection, medication intake at the time of Clinical Research Center overnight visit, and depression and anxiety scores in groups of LC, No LC, and Never-Infected. Pre-existing and new-onset health conditions following SARS-CoV-2 infection were significantly higher in the LC group (**Table S1**). The medication intake at the time of the CRC overnight visit was highest in the LC group, whereas none of the Never-Infected participants took medication (**Table S2**). Questionnaires assessing sleep problems, fatigue, pain interference and mental health all showed higher symptom severity in the LC group than in the No LC group (**Table S3**).

**Table 1:** Participant Characteristics.

|  | **Long COVID<br>(N=31)** | **No Long COVID<br>(N=8)** | **Never-Infected<br>(N=31)** | **Group Effect<br>P value** |
|---|---|---|---|---|
| **Age (years)**<br>*Mean ± SEM*<br>*Range* | 40.0 ± 2.2<br>(22-68 years) | 37.8 ± 3.8<br>(22-50 years) | 36.7 ± 1.9<br>(19-61 years) | 0.512 |
| **BMI (kg/m<sup>2</sup>)**<br>*Mean ± SEM* | 27.7 ± 1.2 | 25.7 ± 1.5 | 25.9 ± 0.7 | 0.395 |
| **Sex (N, %)**<br>*Female*<br>*Male* | 23 (74.2%)<br>8 (25.8%) | 7 (87.5%)<br>1 (12.5%) | 13 (41.9%)<br>18 (58.1%) | 0.009 |
| **Race (N, %)**<br>*Asian*<br>*White*<br>*Black/African American*<br>*Multiracial*<br>*Other* | 1 (3.2%)<br>25 (80.6%)<br>1 (3.2%)<br>4 (12.9%)<br>0 (0%) | 1 (12.5%)<br>4 (50%)<br>2 (25%)<br>1 (12.5%)<br>0 (0%) | 4 (12.9%)<br>12 (38.7%)<br>11 (35.5%)<br>2 (6.5%)<br>2 (6.5%) | 0.021 |
| **Ethnicity (N, %)**<br>*Hispanic*<br>*Non-Hispanic*<br>*Not-Reporting* | 1 (3.2%)<br>30 (96.8%)<br>0 (0%) | 2 (25%)<br>6 (75%)<br>0 (0%) | 4 (12.9%)<br>26 (83.9%)<br>1 (3.2%) | 0.265 |
| **COVID Vaccination (yes,%)** | 30 (96.8%) | 6 (75%) | 5 (16.1%)<sup>1</sup> | <0.001 |
| **LC Duration (months)**<br>*Mean ± SEM*<br>*(Range)* | 20.7 ± 1.8<br>(10-43 months) | Non-applicable | Non-applicable |  |
| **Time of Study Enrollment (Month/Year)**<br>*Range* | 11/2022-03/2024 | 11/2022-03/2024 | 09/2018-03/2022 |  |
| **Hospitalization (N, %)** | 8 (26%) | 0 (0%) | Non-applicable | 0.107 |

### Sleep assessment

#### Questionnaires

LC compared to No LC participants showed higher scores in the PROMIS Sleep Disturbance scale, the Insomnia Severity Index (ISI), the Epworth Sleepiness Scale (ESS), and the Neuro-Quality of Life (Neuro-QoL) Fatigue scale (**Supplementary Table S3**). In the LC group, both PROMIS Sleep Disturbance and Neuro-QoL T-scores were above the population mean; the ISI score suggested the presence of subthreshold insomnia at the group level, while the ESS score was not suggestive of excessive daytime sleepiness at the group level.

**At-home diary-based sleep metrics** showed that LC participants rated their sleep quality and feeling rested as consistently lower, and fatigue as consistently higher, across the 2-week monitoring period, compared with No LC or Never-Infected participants (**Figure 2, left panel**). Ratings aggregated across the 2-week monitoring period showed that LC participants experienced their sleep quality as fair, felt slightly to somewhat rested and experienced fatigue in the moderate range. All ratings differed significantly between the No LC and Never-Infected groups, with both groups rating their sleep quality as good, feeling well-rested, and having low levels of fatigue (**Figure 2, right panel; Table 2**). LC participants reported longer sleep onset latency (SOL) and Wake after Sleep Onset (WASO), resulting in lower sleep efficiency (SE) than No LC and Never-Infected participants (**Table 2**).

**Figure 2:**
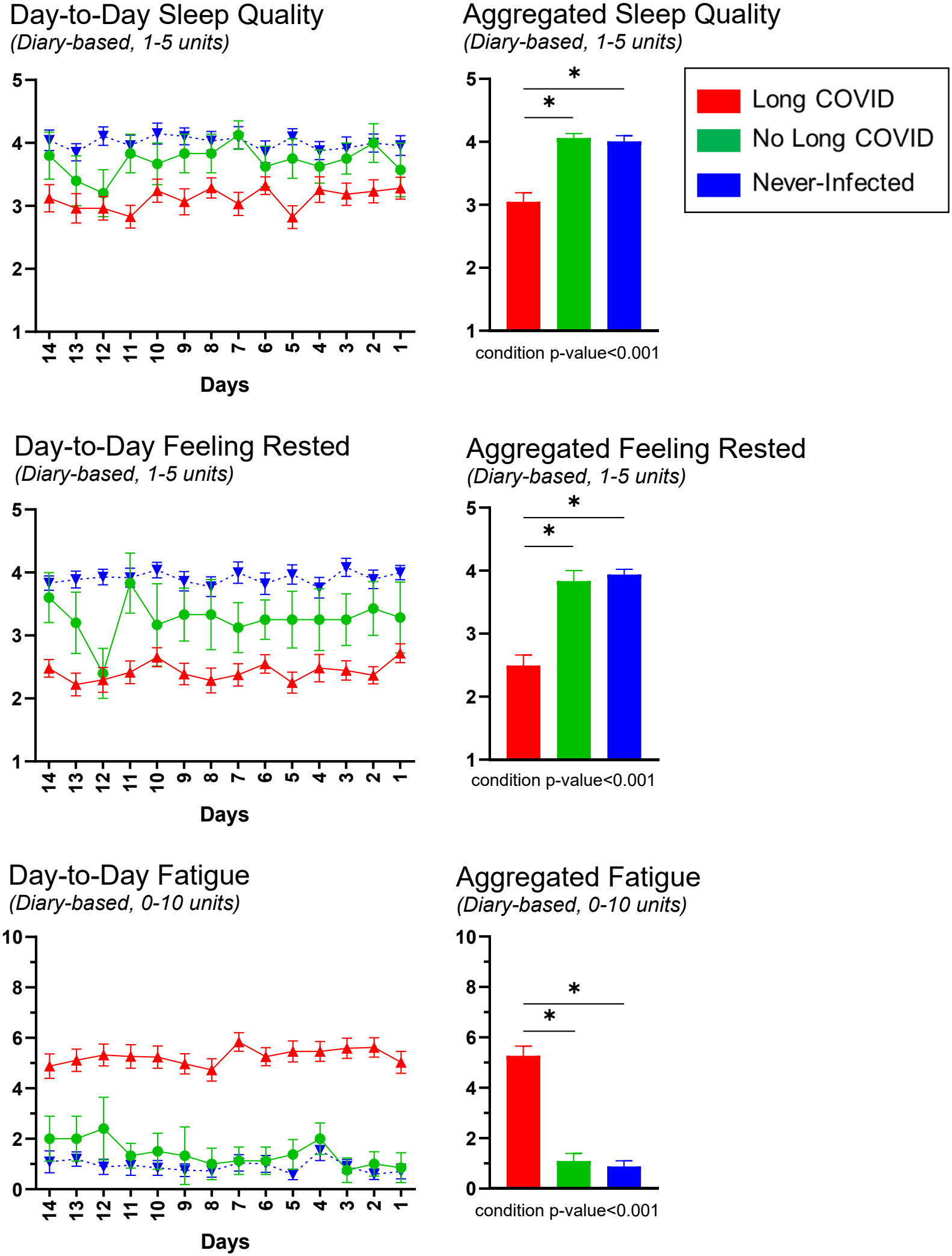
Day-to-day ratings of sleep quality, feeling rested, and fatigue across a 2-week recording period (left panel). The right panel shows ratings aggregated across the 2-week recording period. Day-to-day ratings are depicted as original data (mean ± SEM); aggregated ratings present estimated marginal means ± SEM based on GLMM. * p<0.05 for pairwise comparison.

**Table 2:**
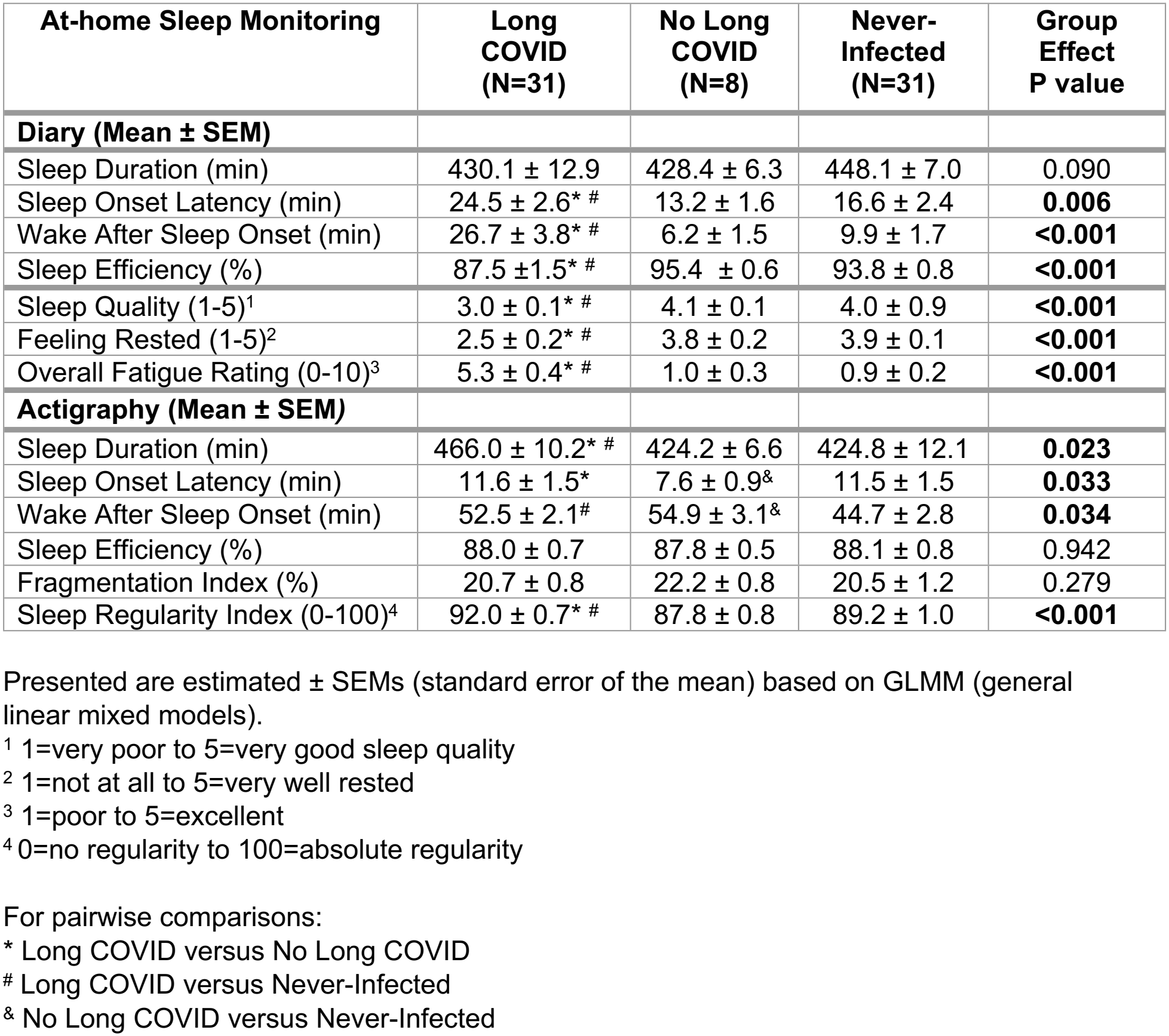
At-home Sleep Monitoring: Diary- and Actigraphy-based Sleep Metrics Across 2-week Monitoring Period.

| **At-home Sleep Monitoring** | **Long COVID<br>(N=31)** | **No Long COVID<br>(N=8)** | **Never-Infected<br>(N=31)** | **Group Effect<br>P value** |
|---|---|---|---|---|
| **Diary (Mean ± SEM)** |  |  |  |  |
| Sleep Duration (min) | 430.1 ± 12.9 | 428.4 ± 6.3 | 448.1 ± 7.0 | 0.090 |
| Sleep Onset Latency (min) | 24.5 ± 2.6* <sup>#</sup> | 13.2 ± 1.6 | 16.6 ± 2.4 | **0.006** |
| Wake After Sleep Onset (min) | 26.7 ± 3.8* <sup>#</sup> | 6.2 ± 1.5 | 9.9 ± 1.7 | **<0.001** |
| Sleep Efficiency (%) | 87.5 ±1.5* <sup>#</sup> | 95.4 ± 0.6 | 93.8 ± 0.8 | **<0.001** |
| Sleep Quality (1-5)<sup>1</sup> | 3.0 ± 0.1* <sup>#</sup> | 4.1 ± 0.1 | 4.0 ± 0.9 | **<0.001** |
| Feeling Rested (1-5)<sup>2</sup> | 2.5 ± 0.2* <sup>#</sup> | 3.8 ± 0.2 | 3.9 ± 0.1 | **<0.001** |
| Overall Fatigue Rating (0-10)<sup>3</sup> | 5.3 ± 0.4* <sup>#</sup> | 1.0 ± 0.3 | 0.9 ± 0.2 | **<0.001** |
| **Actigraphy (Mean ± SEM*)*** |  |  |  |  |
| Sleep Duration (min) | 466.0 ± 10.2* <sup>#</sup> | 424.2 ± 6.6 | 424.8 ± 12.1 | **0.023** |
| Sleep Onset Latency (min) | 11.6 ± 1.5* | 7.6 ± 0.9<sup>&</sup> | 11.5 ± 1.5 | **0.033** |
| Wake After Sleep Onset (min) | 52.5 ± 2.1<sup>#</sup> | 54.9 ± 3.1<sup>&</sup> | 44.7 ± 2.8 | **0.034** |
| Sleep Efficiency (%) | 88.0 ± 0.7 | 87.8 ± 0.5 | 88.1 ± 0.8 | 0.942 |
| Fragmentation Index (%) | 20.7 ± 0.8 | 22.2 ± 0.8 | 20.5 ± 1.2 | 0.279 |
| Sleep Regularity Index (0-100)<sup>4</sup> | 92.0 ± 0.7* <sup>#</sup> | 87.8 ± 0.8 | 89.2 ± 1.0 | **<0.001** |

Presented are estimated ± SEMs (standard error of the mean) based on GLMM (general linear mixed models).
<sup>1</sup> 1=very poor to 5=very good sleep quality
<sup>2</sup> 1=not at all to 5=very well rested
<sup>3</sup> 1=poor to 5=excellent
<sup>4</sup> 0=no regularity to 100=absolute regularity
For pairwise comparisons:
\* Long COVID versus No Long COVID
<sup>#</sup> Long COVID versus Never-Infected
<sup>&</sup> No Long COVID versus Never-Infected

**At-home actigraphy-based sleep metrics** showed that sleep duration, WASO, and SE were relatively constant across the 2-week monitoring period (**Figure 3, left panel**). Sleep duration aggregated across the 2-week monitoring period was slightly higher in LC than in No LC and Never-Infected (**Figure 3, right panel; Table 2**). SOL and WASO were higher in LC compared to Never-Infected (but not compared to No LC). These differences did not affect sleep efficiency (SE), which was over 85% in all groups (**Figure 3, right panel; Table 2**). In addition, the sleep regularity index (SRI), indicating the regularity of sleep-wake patterns, was higher in LC compared to groups of No LC and Never-Infected (**Table 2**).

**Figure 3:**
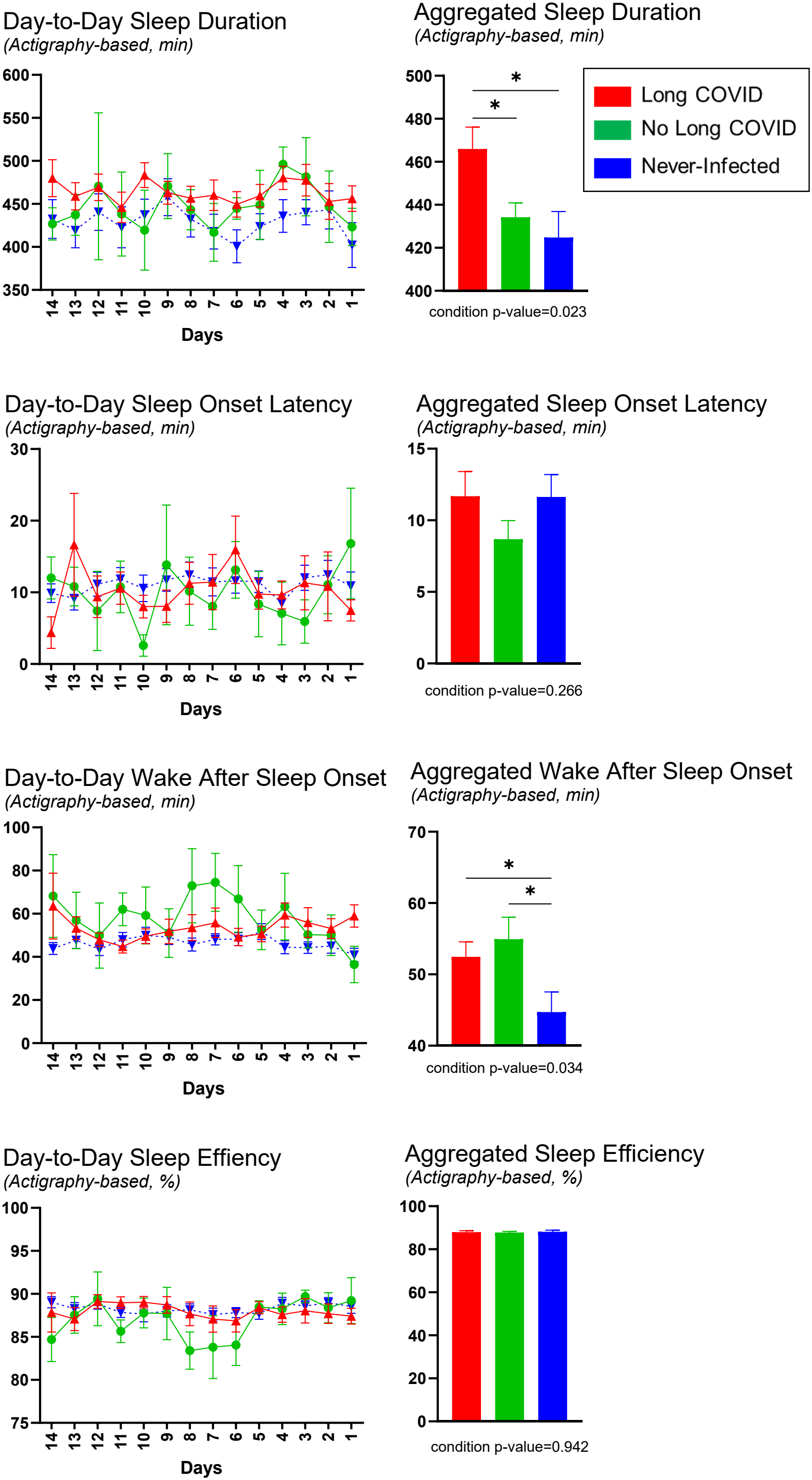
Day-to-day actigraphy-based sleep duration, wake after sleep onset (WASO), and sleep efficiency (SE) across a 2-week recording period (left panel). Right panel shows actigraphy-based sleep metrics aggregated across the 2-week recording period. Day-to-day ratings are depicted as original data (mean ± SEM); aggregated ratings present estimated marginal means ± SEM based on GLMM. *p<0.05 for pairwise comparison.

**In-laboratory single-night polysomnography (PSG)** showed lower total sleep time (TST) in both LC and No LC participants compared to Never-Infected participants. SOL and WASO were highest in LC participants, but did not differ significantly from those of No LC and Never-Infected participants (**Table 3**). Other measures of sleep continuity showed a higher awakening index (EEG arousal of > 15 sec) in the LC and No LC group compared to the Never-Infected group. In contrast, the EEG micro arousal index (EEG arousal of >3 and <15 sec) were not different between the LC group and the groups of No LC and Never-Infected. SE in both the LC and No LC groups was lower than in Never-Infected participants. All groups, though, showed SE over 85%, which is considered a normal sleep efficiency for a first-night PSG recording. With respect to wake and sleep stage amounts (**Figure 4**, **Table 3**), the LC group spent more time in wake and the lighter sleep stage N1 compared to the Never-Infected group. N2 sleep was lowest in the LC groups, while the deepest sleep stage, N3, was highest in LC compared to both No LC and Never-Infected groups. REM sleep was lower in the LC group compared to the Never-Infected group.

**Figure 4:**
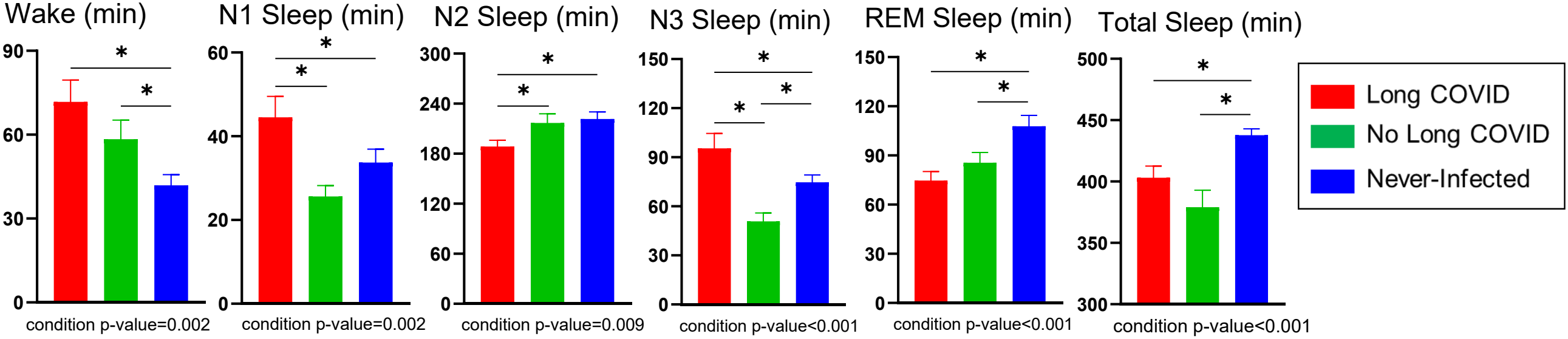
Polysomnography-based duration of sleep stages and wake. Data presented as estimated marginal means ± SEM based on GLMM. *p<0.05 for pairwise comparison.

**Table 3:** In-Laboratory Polysomnography (PSG) Standard Sleep Metrics.

| **PSG (mean + SEM)** | **Long COVID<br>(N=31)** | **No Long COVID<br>(N=8)** | **Never-Infected<br>(N=31)** | **Group Effect<br>P value** |
|---|---|---|---|---|
| Total Sleep Time (TST, min) | 403.1 ± 9.5<sup>#</sup> | 379.1 ± 13.8<sup>&</sup> | 437.7 ± 5.2 | **<0.001** |
| Sleep Onset Latency (SOL, min) | 25.3 ± 8.1 | 10.9 ± 4.3 | 11.9 ± 2.8 | 0.359 |
| Wake After Sleep Onset (WASO, min) | 40.5 ± 6.1* | 21.8 ± 3.5 | 28.2 ± 2.8 | **0.033** |
| Sleep Efficiency (SE, %) | 85.5 ± 1.5<sup>#</sup> | 85.1 ± 2.2<sup>&</sup> | 91.1 ± 0.8 | **<0.001** |
| Awakenings (count/hour) | 3.0 ± 0.2<sup>#</sup> | 2.7 ± 0.3<sup>&</sup> | 2.3 ± 0.2 | **0.025** |
| Arousal Index (count/hour) | 8.6 ± 0.9 | 7.9 ± 0.7<sup>&</sup> | 12.1 ± 1.7 | **0.031** |
| Apnea Hypopnea Index (AHI/hour) | 2.1 ± 0.6 | 1.7 ± 0.2 | 1.9 ± 0.5 | 0.843 |
| Wake (min) | 71.7 ± 7.8<sup>#</sup> | 58.5 ± 6.9<sup>&</sup> | 41.9 ± 3.8 | **0.002** |
| N1 (min) | 44. 5 ± 5.0* | 25.6 ± 2.6<sup>&</sup> | 33.7 ± 3.2 | **0.002** |
| N2 (min) | 188.5 ± 7.5* <sup>#</sup> | 217.0 ± 10.8 | 221.7 ± 8.5 | **0.009** |
| N3 (min) | 95.5 ± 9.0* <sup>#</sup> | 50.8 ± 5.2<sup>&</sup> | 74.6 ± 4.6 | **<0.001** |
| REM (min) | 74.7 ± 5.5<sup>#</sup> | 85.6 ± 6.3<sup>&</sup> | 107.8 ± 6.5 | **<0.001** |
| N1 (% TST) | 11.0 ± 1.1* <sup>#</sup> | 6.8 ± 0.7 | 7.8 ± 0.8 | **0.009** |
| N2 (% TST) | 47.2 ± 1.6* | 57.0 ± 1.3<sup>&</sup> | 50.4 ± 1.8 | **<0.001** |
| N3 (% TST) | 23.7 ± 2.3* <sup>#</sup> | 14.0 ± 1.6 | 17.1 ± 1.1 | **0.004** |
| REM (% TST) | 18.1 ± 1.2* <sup>#</sup> | 22.1 ± 1.2 | 24.7 ± 1.3 | **<0.001** |

For pairwise comparison:
\* Long COVID versus No Long COVID
\# Long COVID versus Never-Infected
& No Long COVID versus Never-Infected

We further explored the temporal distribution of N3 and REM sleep across the night. All three groups showed the expected overnight pattern, with N3 sleep decreasing and REM sleep increasing across successive quarters of the night (p<0.05 for quarterly night effect). The group effect for N3 was due to LC participants having higher N3 sleep in the beginning of the night (second quarter), compared to No LC and Never-Infected participants (**Figure 5**). N3 sleep continued to be higher in LC participants in the second half of the night (third and fourth quarters) compared to No LC participants, but did not differ from Never-Infected participants. With respect to the distribution of REM sleep across the night, the group-by-quarter effect (p<0.05) was due to LC participants having lower REM in the first night half (second quarter) compared to No LC and Never-Infected participants.

**Figure 5:**
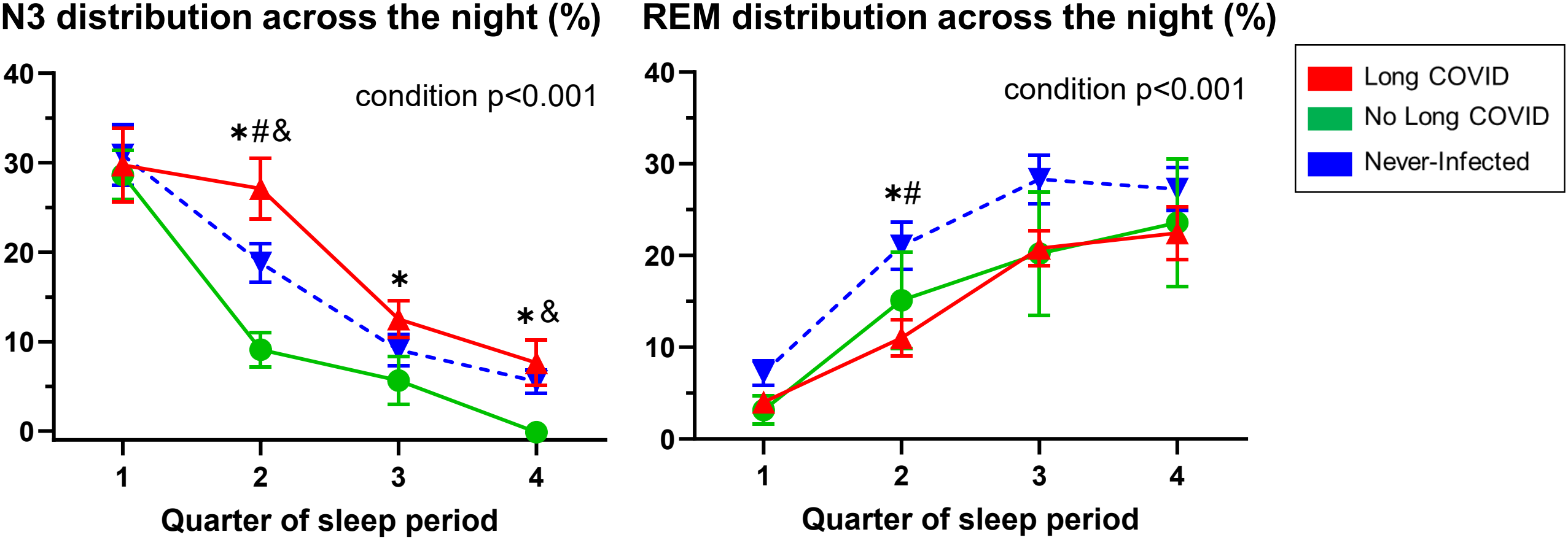
Polysomnography-based distribution of N3 percent and REM percent across the night (quarters 1 to 4). Data presented as estimated marginal means ± SEM based on GLMM. p<0.05 for pairwise comparison between *Long COVID versus No Long COVID, ^#^Long COVID versus Never-Infected, ^&^No Long COVID versus Never-Infected.

### Pain assessment

**At-home spontaneous pain intensity,** assessed through daily diaries over a 2-week monitoring period, showed that LC participants rated their pain as consistently more intense than No LC or Never-Infected participants (**Figure 6, left panel**). Ratings aggregated across the 2-week monitoring period showed that LC participants experienced pain in the moderate range (average intensity 3.4), compared to no pain (average intensity <1) in groups of No LC and Never-Infected (**Figure 6**, **Table 4**). Regarding pain location (**Figure 7**), 58% of LC participants experienced widespread pain on at least 1 day during at-home monitoring period, compared with 12% of No LC participants. The most frequent pain locations were back pain (81% of LC participants), followed by muscle pain (77%), headache (71%), and joint pain (61%). **Figure 8** shows sensitivity to evoked heat and pressure pain. There was no difference for HPT. PPT assessed on the finger was higher in both groups of LC and No LC compared to Never-Infected, but no group difference was observed for PPT assessed at the trapezius. Cold pain tolerance did not differ between groups (**Table 4**).

**Figure 6:**
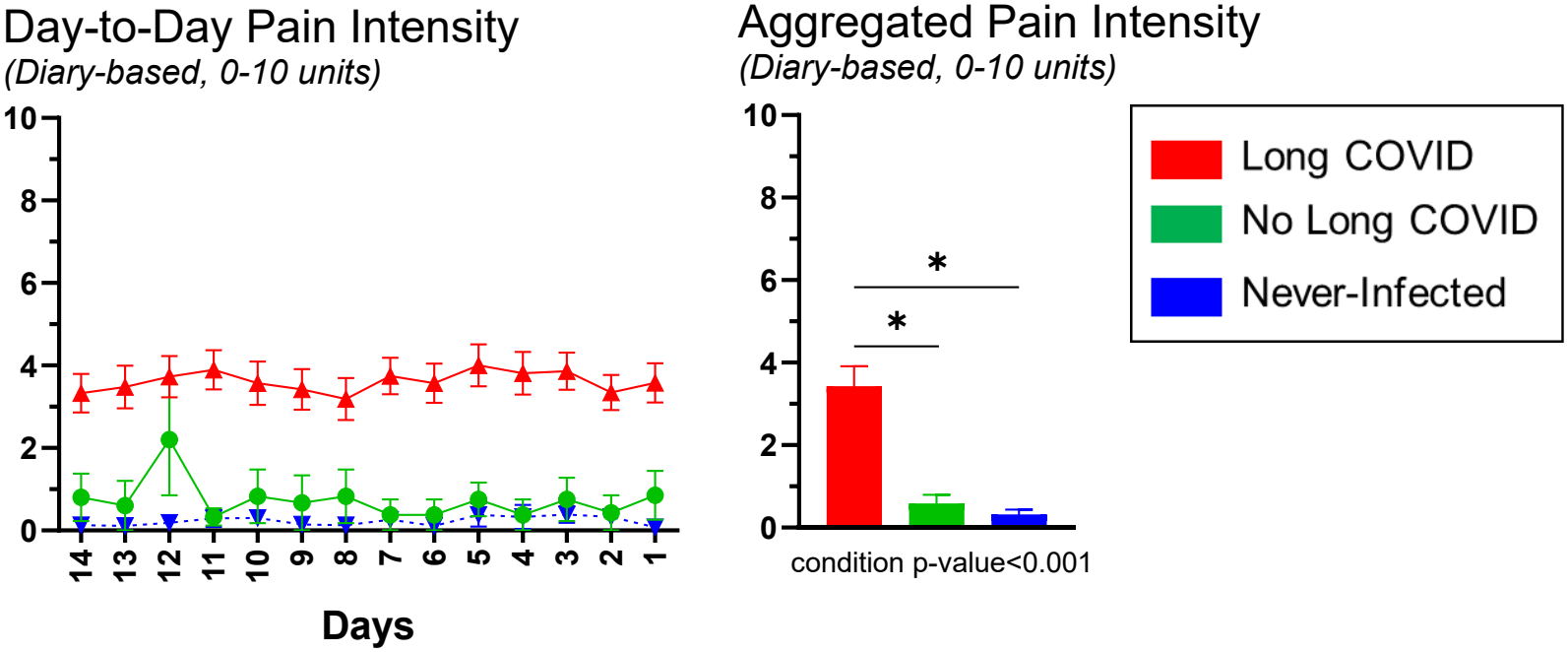
Day-to-day pain intensity ratings. Participants were asked to rate their overall pain intensity daily across a 2-week period (left panel). Right panel shows pain intensity aggregated across the 2-week recording period. Day-to-day pain intensity ratings are depicted as original data ( mean ± SEM), average pain intensity data present estimated marginal means ± SEM based on GLMM. *p<0.05 for pairwise comparison.

**Figure 7:**
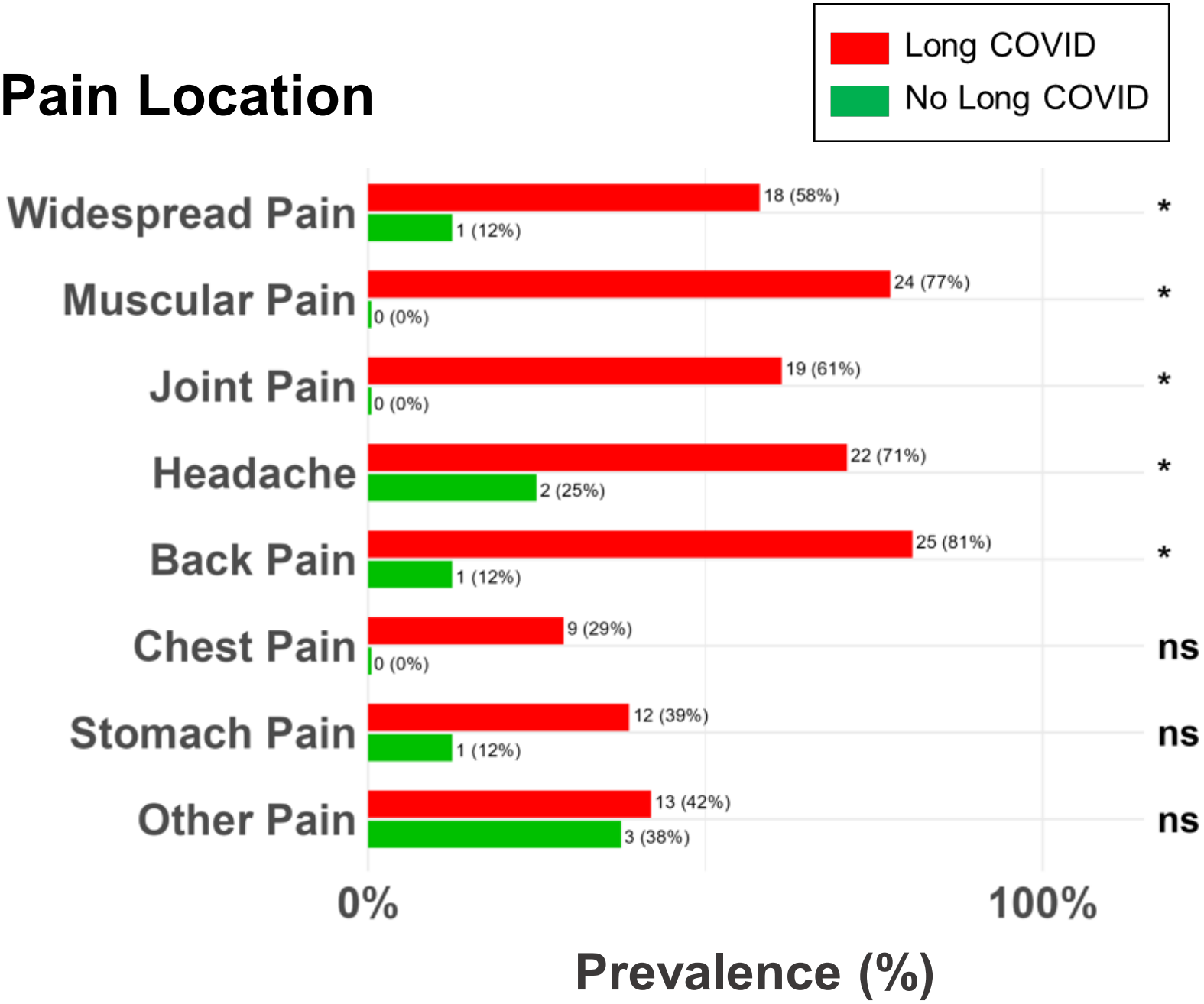
Pain location reported in groups of LC and No LC. Data are presented as percent/number of participants in each group reporting pain at any time across the 2-week at-home monitoring period.

**Figure 8:**
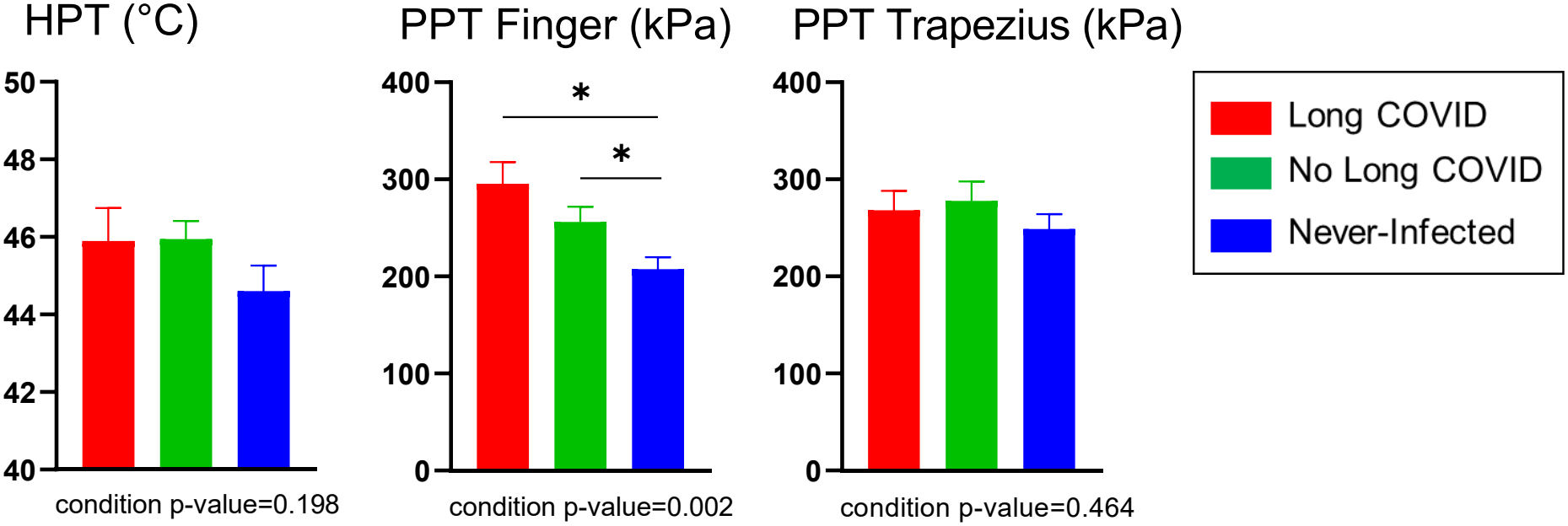
Pain sensitivity to evoked heat and pressure pain in groups of LC and No LC, and Never-Infected. Data are presented as estimated marginal mean ± SEM based on GLMM. HPT, heat pain threshold; PPT, pressure pain threshold. *p<0.05 for pairwise comparison between groups.

**Table 4:** Pain Metrics in Groups of LC, No LC, and Never-Infected.

| **Pain Metrics (mean + SEM)** | **Long COVID<br>(N=31)** | **No Long COVID<br>(N=8)** | **Never-Infected<br>(N=31)** | **Group Effect<br>P value** |
|---|---|---|---|---|
| **Diary (at-home)** |  |  |  |  |
| Spontaneous Pain Intensity (0-10) | 3.4 ± 0.5* <sup>#</sup> | 0.6 ± 0.2 | 0.3 ± 0.1 | **<0.001** |
| **Pain thresholds and tolerance (in-laboratory)** |  |  |  |  |
| HPT (°C) | 45.9 ± 0.8 | 45.9 ± 0.5 | 44.6 ± 0.7 | 0.198 |
| PPT – Finger (kPa) | 295.6 ± 22.4<sup>#</sup> | 256.2 ± 15.7<sup>&</sup> | 207.4 ± 12.5 | **0.002** |
| PPT – Trapezius (kPa) | 265.3 ± 19.8 | 277.9 ± 19.9 | 249.0 ± 15.1 | 0.464 |
| CPT (sec) | 91.9 ± 13.3 | 101.9 ± 9.5 | N/A | 0.543 |
| **Central Pain Modulation (in-laboratory)** |  |  |  |  |
| Pain inhibition |  |  |  |  |
| CPM – lab-specific protocol (AUC) | 20.6 ± 13.0 | -6.5 ± 24.2 | -14.7 ± 23.0 | 0.363 |
| CPM – standard protocol (unit) | -6.8 ± 3.0 | -14.5 ± 3.5 | N/A | 0.126 |
| Pain facilitation |  |  |  |  |
| TS at standard temperature |  |  |  |  |
| Testing temperature (°C) | 48.0 ± 0.0 | 48.0 ± 0.0 | 48.0 ± 0.0 | 1.000 |
| Summation of pain intensity (AUC) | 450.1 ± 47.4<sup>#</sup> | 354.2 ± 25.1<sup>&</sup> | 571.6 ± 36.7 | **<0.001** |
| TS at highest tolerable temperature |  |  |  |  |
| Testing temperature (°C) | 50.2 ± 0.2 | 49.5 ± 0.4 | 50.3 ± 0.2 | 0.892 |
| Summation of pain intensity (AUC) | 658.2 ± 43.8 | 584.7 ± 17.6<sup>&</sup> | 730.4 ± 26.7 | **<0.001** |

HPT, Heat Pain Threshold; PPT, Pressure Pain Threshold; CPT, Cold Paint Tolerance; CPM, Conditioned Pain Modulation; AUC, Area Under the Curve; kPa, kilopascal
For pairwise comparison:
\* Long COVID versus No Long COVID
\# Long COVID versus Never-Infected
& No Long COVID versus Never-Infected

**In-laboratory central pain modulation: Central pain inhibition** was assessed using two CPM protocols (**Figure 9**), a standard protocol following recommendations by the QST community (Yarnitsky *et al*., 2010) and a lab-specific protocol (see Methods for details). In the standard CPM protocol, LC participants showed lower pain inhibition than No LC participants, but this difference did not reach significance. Similarly, in the lab-specific CPM protocol, LC participants showed less pain inhibition compared to No LC and Never-Infected participants, but this difference did not reach significance. **Central pain facilitation** was assessed through two temporal summation (TS) sequences of consecutive heat pulses. TS at a standard temperature of 48°C was higher in both LC and No-LC participants than in Never-Infected participants (**Table 4**). TS at the highest tolerable temperature was not different between the LC and the other two groups, whereas TS was lower in the No LC group than in the Never-Infected group (**Table 4**, **Figure 10**).

**Figure 9:**
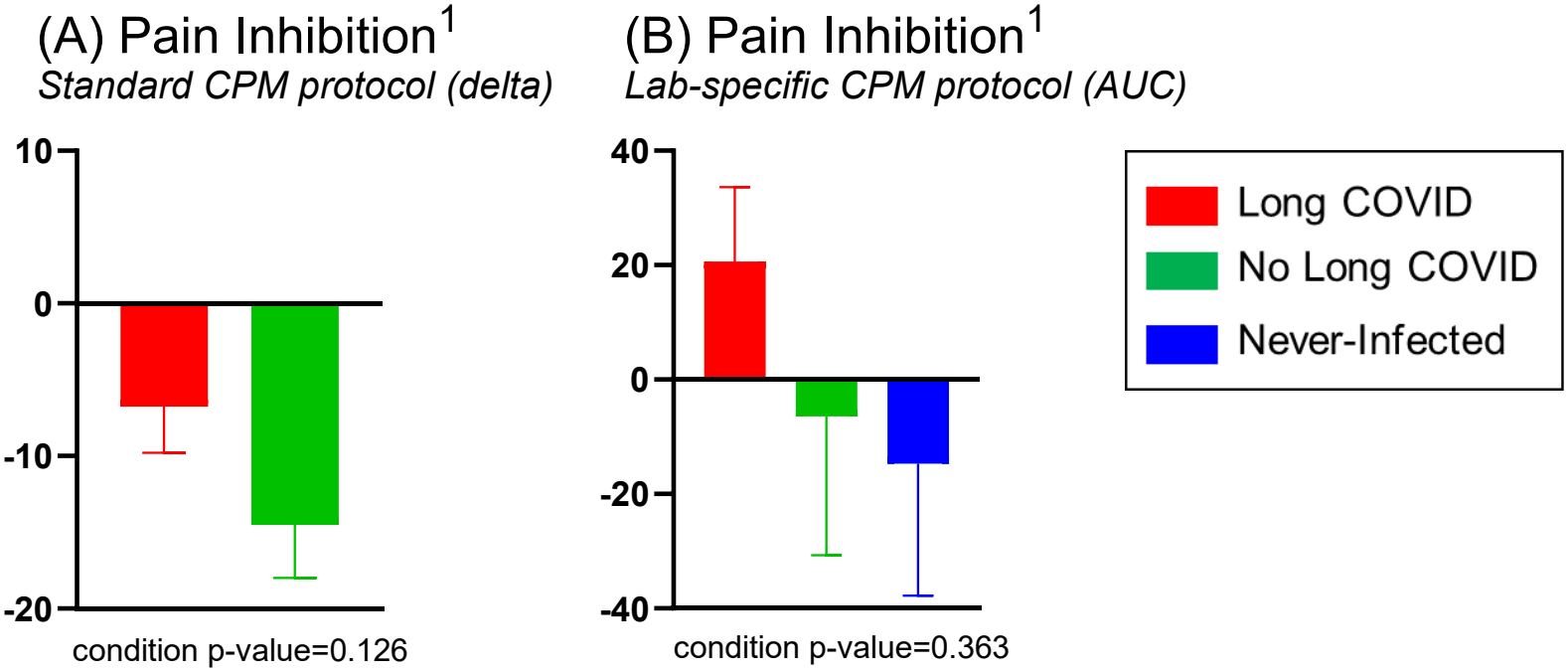
Central pain-inhibitory capacity in groups of LC, No LC, and Never-Infected. (A) Standard CPM protocol (not assessed in Never-Infected), (B) Lab-specific CPM protocol. Data are presented as estimated marginal means ± SEM based on GLMM. CPM, conditioned pain modulation. ^1^Lower values indicate better pain-inhibitory capacity.

**Figure 10:**
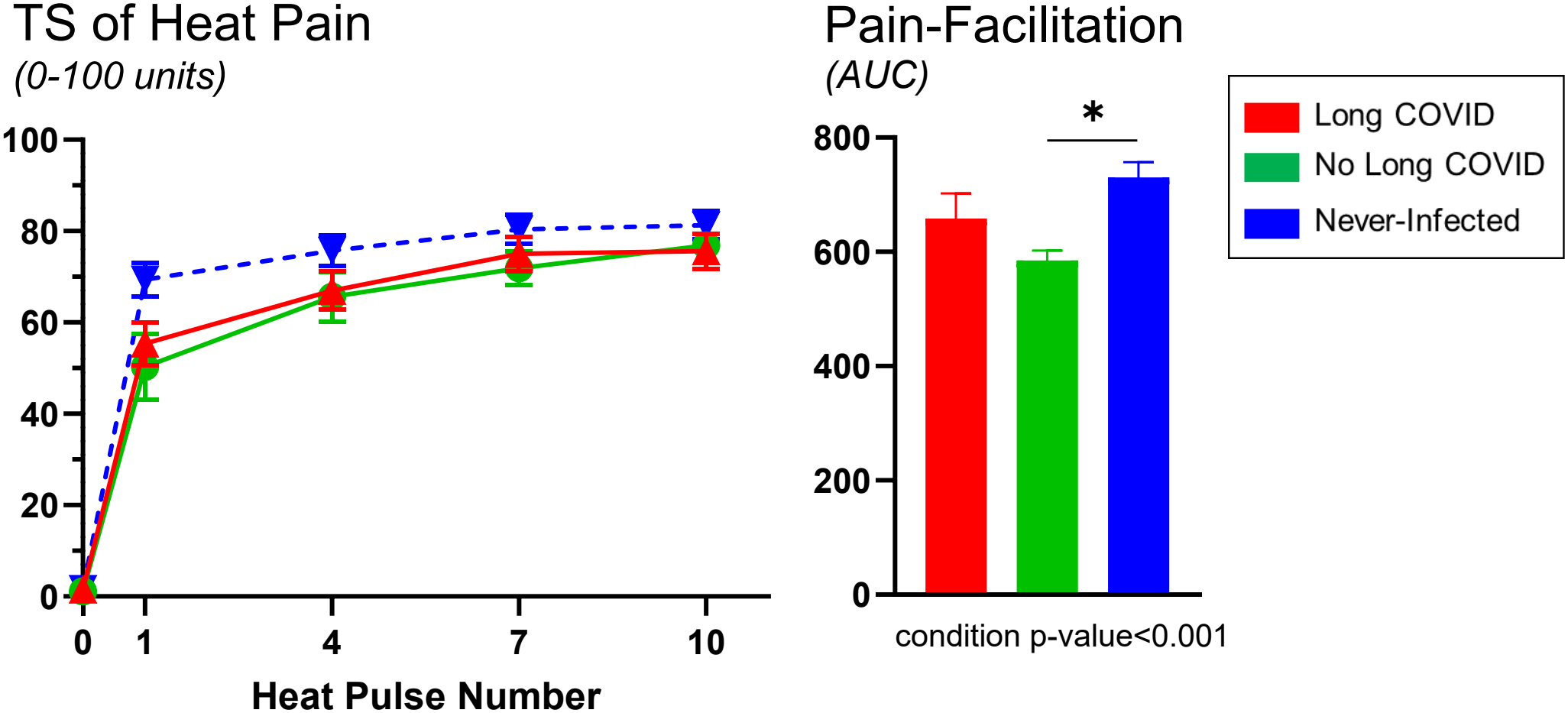
Central pain-facilitatory capacity in groups of LC, No LC, and Never-Infected. The left panel shows pain intensity ratings of the TS sequence consisting of 10 consecutive heat pulses at the highest tolerable temperature. The right panel shows the AUC for pain intensity ratings. Data are presented as original data (mean ± SEM, left panel) and estimated marginal means ± SEM based on GLMM (right panel). *p<0.05 for group comparison. TS, temporal summation of pain. AUC, area under the curve.

**Figure 11** shows the associations between symptom burden (spontaneous pain, sleep quality, feeling rested, and fatigue) and experimental measures of pain (QST) and objective measures of sleep (actigraphy, PSG) in participants with LC. Measures of **QST** were not associated with symptom burden, except for an association between lower restfulness of sleep and higher-pressure pain sensitivity (assessed at the finger). Higher **actigraphy**-based sleep onset latency was associated with greater symptom burden, i.e., greater spontaneous pain, lower sleep quality, and greater fatigue intensity. **PSG**-derived sleep metrics of frequent awakenings and EEG arousals, as well as PSG-derived shorter sleep duration were most strongly associated with multiple symptoms, including greater pain, lower sleep quality, and greater fatigue. PSG-derived lower amounts of N3 and REM further correlated with increased spontaneous pain. The feeling of non-restful sleep was not associated with any of the experimental/objective pain and sleep measures (except for pressure sensitivity).

**Figure 11:**
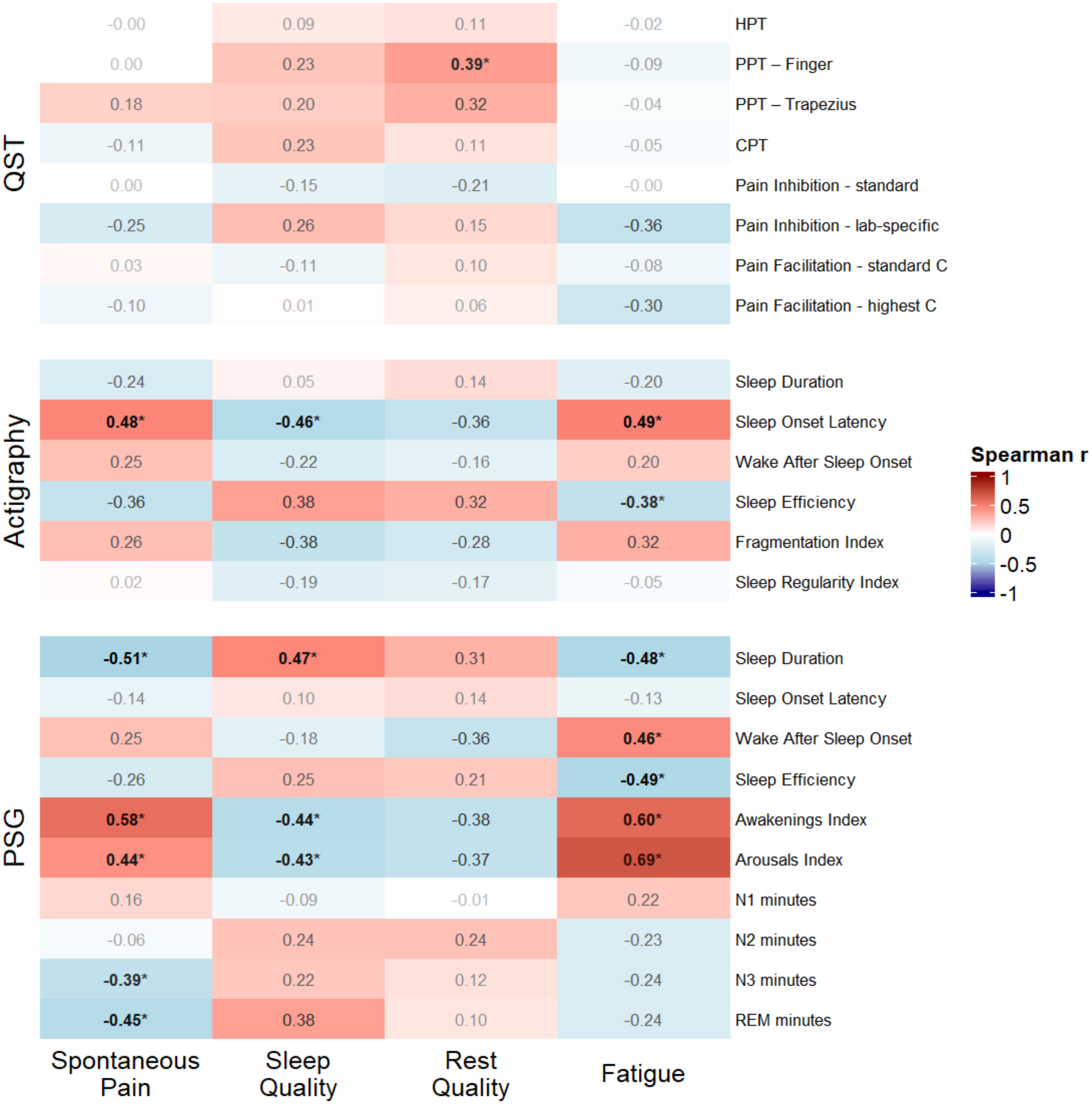
Heat map correlations between symptom burden in participants with Long COVID (N=31) and experimental/objective assessments of pain and sleep. Symptoms of spontaneous pain, sleep quality, restfulness of sleep, and fatigue were assessed across a 2-week at-home daily monitoring period. Actigraphy-based sleep metrics are based on a 2-week at-home monitoring period, while QST and PSG were assessed in the laboratory. Depicted are Spearman’s rank correlations. Darker red indicates greater positive correlations; darker blue indicates greater negative correlations. QST, Quantitative Somatosensory Testing; PSG, polysomnography; standard C, testing at 48°C; highest C, testing at the highest tolerable temperature in °C.

### Sex differences

Sex differences were absent for pain symptoms, sleep quality, non-restful sleep, and fatigue (sex by group, all >0.05). There were no sex differences in diary- or actigraphy-based sleep metrics (sex by group, all >0.05). PSG-based metrics indicate lower SE, higher SOL, and higher WASO in females with LC compared to males with LC, whereas this sex difference was not observed in the Never-Infected group (sex by group all <0.05). For QST, a sex-by-group effect (p<0.05) was observed for the lab-specific pain inhibition protocol, with less pain inhibition in non-infected females than in non-infected males. In comparison, pain inhibition was greater in LC females compared to LC males (**Supplementary Table S4**).

## DISCUSSION

This investigation showed that participants with Long COVID (LC) experienced a consistently high day-to-day burden of pain, poor sleep quality, poor restfulness of sleep, and fatigue compared to those who fully recovered from the infection (No LC) and those who were never infected. However, experimental measures of pain sensitivity, central pain modulation, and objective sleep were overall less indicative of the experienced symptoms, suggesting that these laboratory-based assessments were unable to capture the high symptom burden in LC. Despite limited differences in laboratory-based pain/sleep measures between individuals with and without LC, associative findings indicated that frequent EEG arousals and reduced N3 and REM sleep were most strongly linked with symptom burden in LC, suggesting further investigations into the relevance of certain sleep characteristics for symptom burden.

### Pain in Long COVID

Symptoms of pain in LC have been generally assessed with a single question, with little or no information on severity or day-to-day variation. The current findings show that day-to-day spontaneous pain severity in LC was consistently in the moderate range, clearly above levels observed in individuals who fully recovered or were never-infected. The most frequent pain types/locations were widespread pain, muscle pain, joint pain, back pain, and headache, with each type experienced by over 60% of LC participants. Pain was reported in almost all studies conducted so far, with a diverse range of pain locations (Fernández-de-Las-Peñas *et al*., 2024; Kerzhner *et al*., 2024). Based on a meta-analytical review including 26 studies, the most commonly reported pain symptoms were widespread pain, muscle pain, and joint pain (Kerzhner *et al*., 2024). Pain can originate through various mechanisms, one of which is impairment of **central descending pain-inhibitory pathways**. Reduced pain inhibition and/or increased pain facilitation underlies nociplastic type of pain (Kaplan *et al*., 2024). A common feature of this type of pain is that it is widespread, affecting multiple body regions, and is highly comorbid with sleep disturbance, fatigue, and cognitive impairments (Fernández-de-Las-Peñas *et al*., 2022; Kaplan *et al*., 2024). All of these symptoms are common in LC, suggesting dysfunctions in central pain modulation as the driver of nociplastic type of pain. In the current study, LC participants showed reduced capacity to inhibit pain in both descending pain-inhibitory testing protocols; however, this reduction did not differ significantly from that of the control groups. LC participants also did not show elevated pain facilitation in both temporal summation testing protocols. Pain inhibition and pain facilitation in LC was also not associated with spontaneous pain, sleep quality, restfulness of sleep, or fatigue, suggesting that descending pain modulation is unlikely to account for symptom burden in LC. The lack of effect may relate to a small sample size, which is less likely to capture the large inter-individual variability in the pain-modulatory system (Li *et al*., 2025). Given the central role of the pain-modulatory system in driving pain, particularly nociplastic type of pain, it is important to examine this system in LC using methodologies beyond QST. Specifically, neuroimaging techniques have provided evidence for abnormal descending pain modulation in chronic pain associated with fibromyalgia (Jensen *et al*., 2012), for instance, but have not been performed in LC to date. Of note, differences between the experienced and experimental assessments of pain are not specific to LC and have been observed in other chronic pain populations, such as fibromyalgia and low back pain (Petersen *et al*., 2025).

### Sleep in Long COVID

Sleep problems, as pain, are common in LC, with symptoms of insomnia and non-restful sleep as two of the most frequently reported sleep complaints (Davis *et al*., 2021; Moura *et al*., 2022). Based on day-to-day **diary** reporting, LC participants in this study consistently rated their sleep quality as fair, felt continually less rested than those who fully recovered or were never infected, and consistently experienced fatigue in the moderate range. Day-to-day evaluations of subjective sleep in LC have not been reported to date, but one study found that 41% of LC participants had moderate to severe sleep disturbance as assessed by the PROMIS Sleep Disturbance scale (Pena-Orbea *et al*., 2023). For comparison, 32% of LC participants in the current study reported moderate or greater sleep disturbance. Compared to diary-based sleep estimates, objective **actigraphy-derived** measures were overall less different between LC and controls. A similar divergence between subjective and wearable-based sleep estimates have been observed in other clinical populations, including fibromyalgia (Hinchado *et al*., 2023), insomnia (Kudo *et al*., 2024), and chronic musculoskeletal pain (Montesino-Goicolea *et al*., 2025), suggesting that objective wearable-based measures may not fully capture the subjective experience of sleep. Somewhat unexpectedly, the **actigraphy**-based higher day-to-day sleep regularity index was higher in LC than in fully recovered and never-infected individuals. Sleep regularity has been shown to play a key role in physical and mental health, including sleep quality (Hartstein *et al*., 2025). A recent study analyzing wearable sleep data (Fitbit) reported that higher irregular sleep patterns in LC were among the strongest discriminators between individuals with and without LC (Parthasarathy *et al*., 2025). These discrepant findings may be due to several factors, including the sample type and size or timing of data collection relative to LC onset. Regarding **PSG**-based sleep metrics, sleep efficiency averaged 85% in both LC and fully recovered participants. While this was lower than in never-infected individuals, it is within the expected range for a first-night PSG. Regarding sleep stages, the finding of higher deep N3 sleep time in LC compared with fully recovered and never-infected individuals has been also reported in a meta-analytical review in ME/CFS syndrome patients (Mohamed *et al*., 2023). An increase in N3 sleep may have multiple underlying causes. Homeostatic mechanisms primarily regulate N3 sleep and are a function of prior wakefulness (Dijk *et al*., 1990; Franken and Dijk, 2024). An increase in N3 duration and activity is a typical feature of recovery sleep following sleep deprivation. From this perspective, the elevated N3 sleep in LC participants might suggest an increased homeostatic drive due to insufficient sleep. Changes in N3 sleep do not only reflect alterations in homeostatic processes but may also be influenced by medications. For instance, the antidepressant medication trazodone has been shown to increase N3 sleep (Montgomery *et al*., 1983). GABAergic medications, such as pregabalin and gabapentin, have been shown to increase N3 sleep in adults (McAnally *et al*., 2020). Furthermore, given that N3 sleep is considered a restorative state necessary for various physiological processes (Léger *et al*., 2018), one may speculate that the increased N3 sleep may reflect a compensatory mechanism to restore and normalize physiological processes that remain dysregulated in LC. While this exploratory investigation cannot identify the drivers of higher N3 sleep in individuals with LC, findings may support future research into in-depth characterization of slow waves and other sleep structures that may offer insights into the potential role of sleep in the various physiological dysregulations reported in LC. Lastly, REM sleep amounts were reduced not only in individuals with LC but also in those who had fully recovered from the infection, compared with individuals who were never infected. Similar to N3, REM sleep – though primarily regulated by circadian mechanisms – can be influenced by medications, including benzodiazepines and antidepressants (Mendonça *et al*., 2023; Palagini *et al*., 2013), which may have contributed to this effect.

### Associations between sleep measures and symptom burden

Among the various objective sleep measures explored in LC, some of the EEG-derived measures showed a connection with observed symptom burden. Specifically, shorter sleep duration, as well as frequent EEG arousals were associated with higher symptom burden – namely, increased pain, poorer sleep quality, and greater fatigue. Additionally, lower amounts of N3 and REM sleep were moderately associated with higher pain severity. These associations appeared to be specific to the LC group, as corresponding correlations between symptom burden and EEG arousal measures, as well as N3 and REM sleep, were not observed in never-infected individuals. Changes in certain EEG sleep measures have been observed in other disease states, such as increased EEG alpha intrusions or alpha-delta sleep in fibromyalgia (Choy, 2015). The current findings suggest a potential importance of sleep duration and frequent EEG arousals, as well as N3 and REM sleep in modulating symptom burden in LC, with this pattern not evident in never-infected controls, supporting further investigations, and potentially manipulations, of certain EEG sleep features aimed at attenuating symptom burden.

### Sex differences

Female sex is a risk factor for developing LC (Bai *et al*., 2022; Shah *et al*., 2025). Females with LC also present with more severe and persistent symptoms (Pelà *et al*., 2022; Taquet *et al*., 2021). The current study did not reveal sex differences in symptom burden, contradicting findings from larger cohorts. It also did not suggest profound differences in experimental pain measures or objective sleep measures. This may relate to the small sample size in relation to the variability observed across measures.

### Limitations

One limitation of this explorative investigation was the small sample size. It is well recognized that LC results from dysregulation of multiple biological functions and presents with heterogeneous clinical presentation. Many subtypes of Long COVID (e.g., dysautonomia type, ME/CSF type, neuro type) are most likely driven by different combinations of biological mechanisms and require different treatments (Peluso and Deeks, 2024; Zhang *et al*., 2023). With this perspective in mind, given the small sample size, categorization into more homogenous phenotypes is not possible. Furthermore, the potential effects of medications on sleep and pain outcomes are a potential limitation. While we carefully reconciled medications at the time of the in-laboratory visit, statistically adjusting for medication classes in a small sample is not unsound.

## Conclusion

In conclusion, individuals with LC exhibited a consistently high day-to-day symptom burden of widespread and localized pain, poor sleep quality, non-restorative sleep, and fatigue. These symptoms were less clearly reflected in experimental measures of pain sensitivity and central pain modulation, or in objective measures of sleep. Despite overall limited differences in laboratory-based pain/sleep measures between individuals with and without LC, PSG-derived measures of frequent EEG arousals, in particular, were associated with a higher symptom burden in LC, whereas a shorter amounts of N3 and REM were particularly associated with greater spontaneous pain. These preliminary findings support the need for further investigations into specific sleep features, such as microstructural elements, in large LC cohorts that include subtypes, which may clarify the restorative role of sleep in symptom persistence in LC.

## ACKNOWLEDGEMENT

We thank the nursing staff, the dieticians, and the medical research assistants at the Clinical Research Center at Beth Israel Deaconess Medical Center for their great support in carrying out the study protocols. We also thank our team members Jennifer Scott-Sutherland and Michael Doyle as well as the many research students in our lab for their excellent support in conducting the study. Finally, we thank all volunteers for participating in this research study.

## DATA AVAILABILITY STATEMENT

All data and analyses supporting the findings of the present study are included in the manuscript and/or the supplementary file. Original raw data are not publicly available due to local data policy regulations but will be made available for research upon reasonable request to the corresponding author.

## Supplementary Information

**Supplementary Table S1:** Comorbid pre-existing and new onset conditions.

| **Comorbidities** | **Long COVID<br>N=31** | **No Long COVID<br>N=8** | **Never Infected<br>N=31** |
|---|---|---|---|
| **Cardiometabolic, N (%)**<br>*Pre-existing*<br>*New onset* | 4 (12.9%)<br>6 (19.4%) | 1 (12.5%)<br>0 (0%) | 0 (0%)<br>0 (0%) |
| **Neurological/Psychiatric, N (%)**<br>*Pre-existing*<br>*New onset* | 11 (35.5%)<br>8 (25.8%) | 1 (12.5%)<br>0 (0%) | 0 (0%)<br>0 (0%) |
| **Immunopathological, N (%)**<br>*Pre-existing*<br>*New onset* | 3 (9.7%)<br>5 (16.1%) | 0 (0%)<br>0 (0%) | 0 (0%)<br>0 (0%) |
| **Pulmonary, N (%)**<br>*Pre-existing*<br>*New onset* | 4 (12.9%)<br>3 (9.7%) | 0 (0%)<br>0 (0%) | 0 (0%)<br>0 (0%) |
| **Other<sup>1</sup>, N (%)**<br>*Pre-existing*<br>*New onset* | 3 (9.7%)<br>2 (6.5%) | 1 (12.5%)<br>0 (0%) | 0 (0%)<br>0 (0%) |

<sup>1</sup>Other comorbidities include: endocrine and gastrointestinal conditions.

**Supplementary Table S2:** Medications at time of in-laboratory stay.

| **Medications** | **Long COVID<br>N=31** | **No Long COVID<br>N=8** | **Never Infected<br>N=31** |
|---|---|---|---|
| **Cardiometabolic, N (%)** | 9 (29.0%) | 1 (12.5%) | 0 (0%) |
| **Neurological/Psychiatric, N (%)** | 15 (48.4%) | 1 (12.5%) | 0 (0%) |
| **Anti-inflammatory, N (%)** | 13 (41.9%) | 1 (12.5%) | 0 (0%) |
| **Other<sup>1</sup>, N (%)** | 12 (38.7%) | 2 (25.0%) | 0 (0%) |

<sup>1</sup>Other medications include: Endocrine (except contraceptives), gastrointestinal medications, vitamins and supplements.

**Supplementary Table S3:**
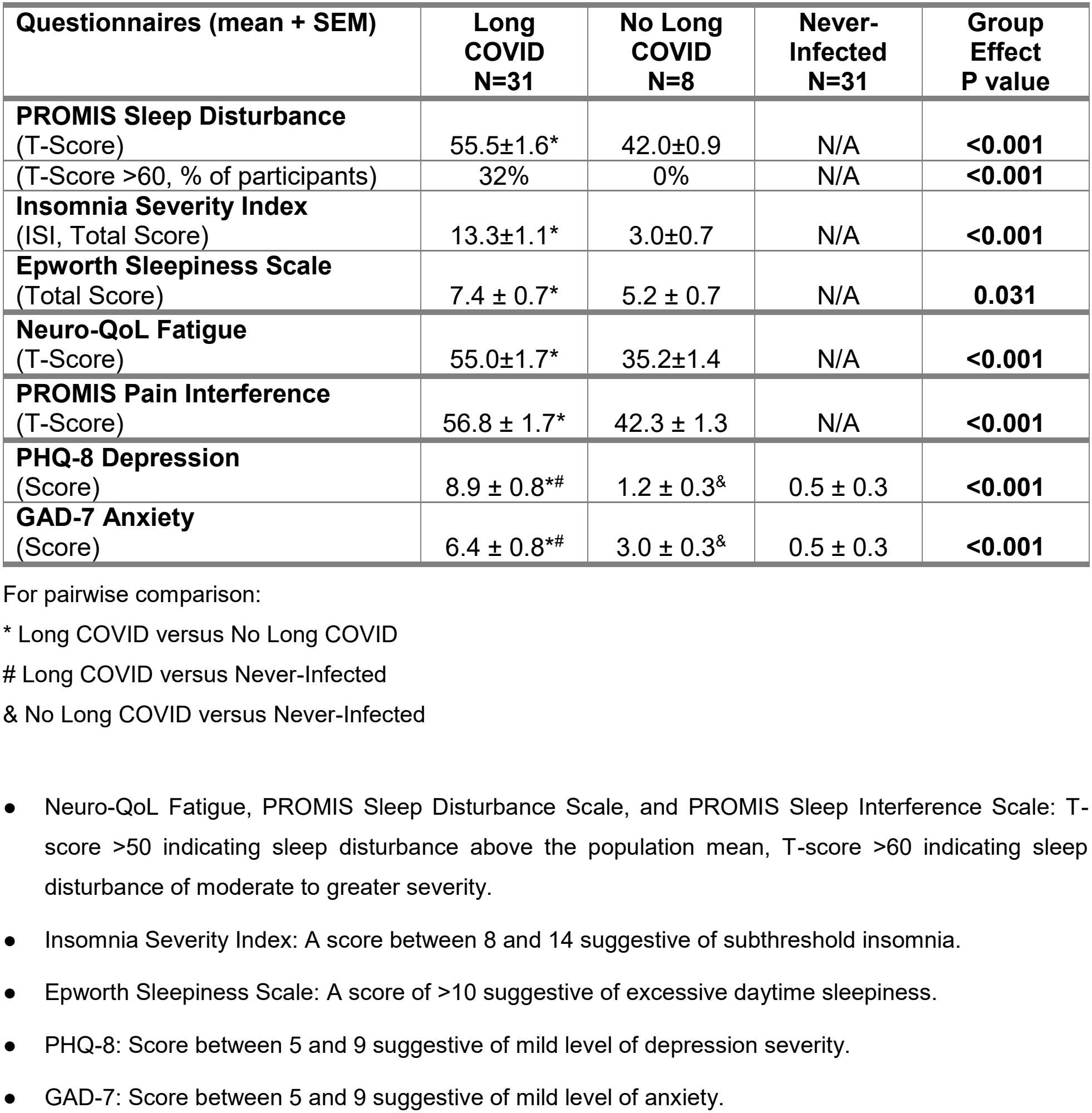
Questionnaires assessing sleep problems, fatigue, pain interference, and mental health.

| **Questionnaires (mean + SEM)** | **Long COVID<br>N=31** | **No Long COVID<br>N=8** | **Never-Infected<br>N=31** | **Group Effect<br>P value** |
|---|---|---|---|---|
| **PROMIS Sleep Disturbance**<br>(T-Score) | 55.5±1.6* | 42.0±0.9 | N/A | **<0.001** |
| (T-Score >60, % of participants) | 32% | 0% | N/A | **<0.001** |
| **Insomnia Severity Index**<br>(ISI, Total Score) | 13.3±1.1* | 3.0±0.7 | N/A | **<0.001** |
| **Epworth Sleepiness Scale**<br>(Total Score) | 7.4 ± 0.7* | 5.2 ± 0.7 | N/A | **0.031** |
| **Neuro-QoL Fatigue**<br>(T-Score) | 55.0±1.7* | 35.2±1.4 | N/A | **<0.001** |
| **PROMIS Pain Interference**<br>(T-Score) | 56.8 ± 1.7* | 42.3 ± 1.3 | N/A | **<0.001** |
| **PHQ-8 Depression**<br>(Score) | 8.9 ± 0.8*<sup>#</sup> | 1.2 ± 0.3<sup>&</sup> | 0.5 ± 0.3 | **<0.001** |
| **GAD-7 Anxiety**<br>(Score) | 6.4 ± 0.8*<sup>#</sup> | 3.0 ± 0.3<sup>&</sup> | 0.5 ± 0.3 | **<0.001** |

For pairwise comparison:
\* Long COVID versus No Long COVID
\# Long COVID versus Never-Infected
& No Long COVID versus Never-Infected
● Neuro-QoL Fatigue, PROMIS Sleep Disturbance Scale, and PROMIS Sleep Interference Scale: T-score >50 indicating sleep disturbance above the population mean, T-score >60 indicating sleep disturbance of moderate to greater severity.
● Insomnia Severity Index: A score between 8 and 14 suggestive of subthreshold insomnia.
● Epworth Sleepiness Scale: A score of >10 suggestive of excessive daytime sleepiness.
● PHQ-8: Score between 5 and 9 suggestive of mild level of depression severity.
● GAD-7: Score between 5 and 9 suggestive of mild level of anxiety.

**Supplementary Table S4:**
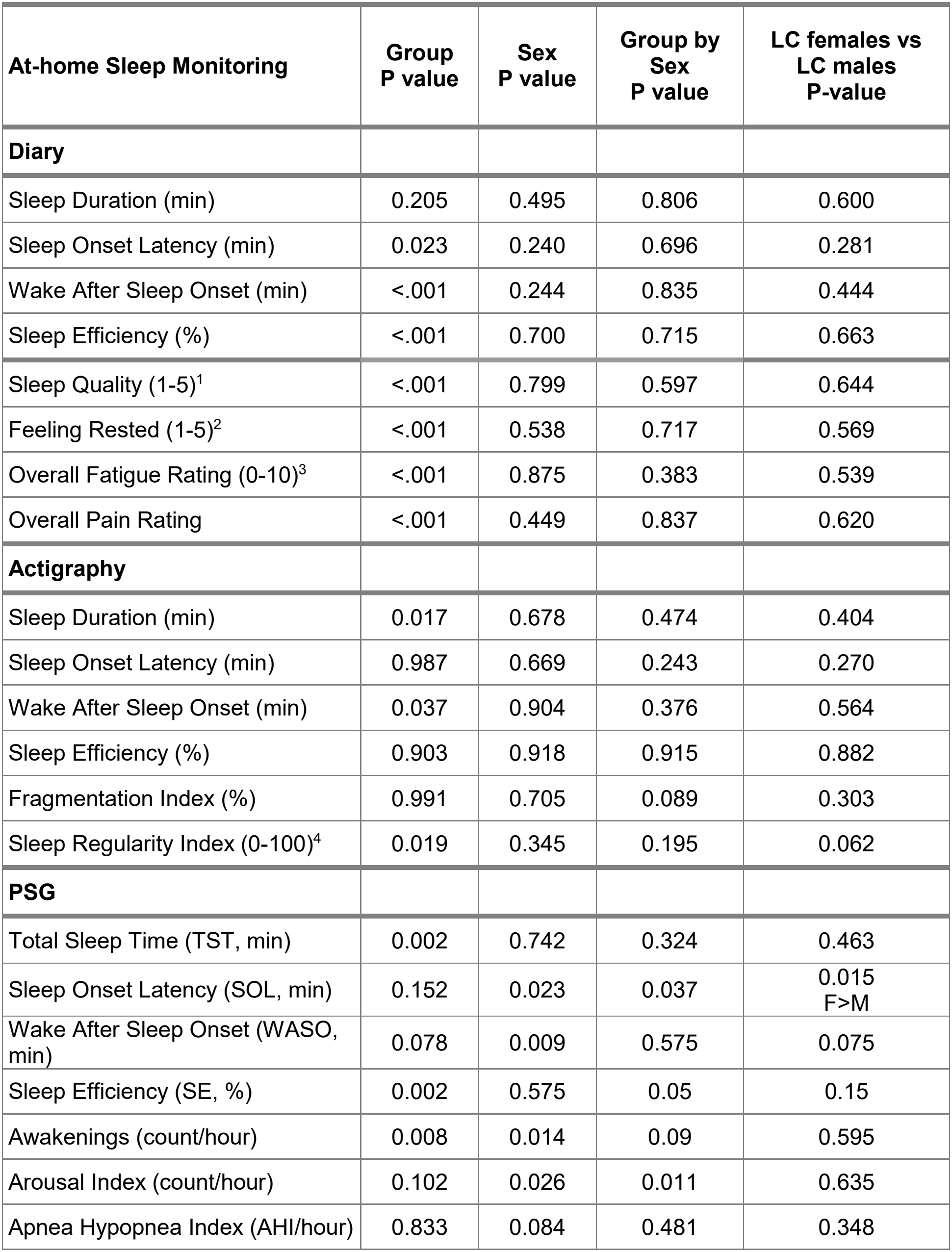
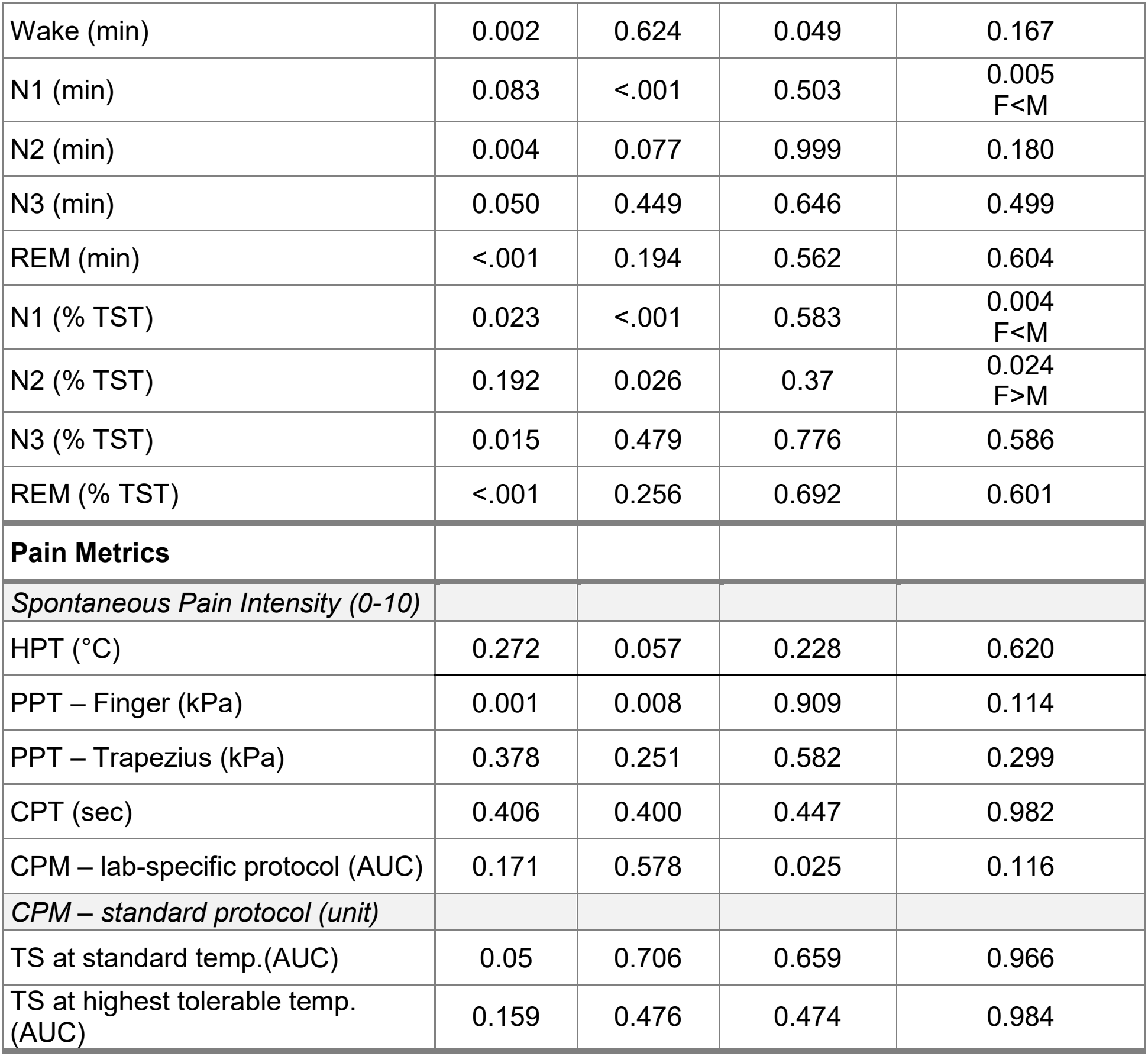
Sex differences in groups of Long COVID and Never-Infected.

| **At-home Sleep Monitoring** | **Group<br>P value** | **Sex<br>P value** | **Group by Sex<br>P value** | **LC females vs LC males<br>P-value** |
|---|---|---|---|---|
| **Diary** |  |  |  |  |
| Sleep Duration (min) | 0.205 | 0.495 | 0.806 | 0.600 |
| Sleep Onset Latency (min) | 0.023 | 0.240 | 0.696 | 0.281 |
| Wake After Sleep Onset (min) | <.001 | 0.244 | 0.835 | 0.444 |
| Sleep Efficiency (%) | <.001 | 0.700 | 0.715 | 0.663 |
| Sleep Quality (1-5)<sup>1</sup> | <.001 | 0.799 | 0.597 | 0.644 |
| Feeling Rested (1-5)<sup>2</sup> | <.001 | 0.538 | 0.717 | 0.569 |
| Overall Fatigue Rating (0-10)<sup>3</sup> | <.001 | 0.875 | 0.383 | 0.539 |
| Overall Pain Rating | <.001 | 0.449 | 0.837 | 0.620 |
| **Actigraphy** |  |  |  |  |
| Sleep Duration (min) | 0.017 | 0.678 | 0.474 | 0.404 |
| Sleep Onset Latency (min) | 0.987 | 0.669 | 0.243 | 0.270 |
| Wake After Sleep Onset (min) | 0.037 | 0.904 | 0.376 | 0.564 |
| Sleep Efficiency (%) | 0.903 | 0.918 | 0.915 | 0.882 |
| Fragmentation Index (%) | 0.991 | 0.705 | 0.089 | 0.303 |
| Sleep Regularity Index (0-100)<sup>4</sup> | 0.019 | 0.345 | 0.195 | 0.062 |
| **PSG** |  |  |  |  |
| Total Sleep Time (TST, min) | 0.002 | 0.742 | 0.324 | 0.463 |
| Sleep Onset Latency (SOL, min) | 0.152 | 0.023 | 0.037 | 0.015<br>F>M |
| Wake After Sleep Onset (WASO, min) | 0.078 | 0.009 | 0.575 | 0.075 |
| Sleep Efficiency (SE, %) | 0.002 | 0.575 | 0.05 | 0.15 |
| Awakenings (count/hour) | 0.008 | 0.014 | 0.09 | 0.595 |
| Arousal Index (count/hour) | 0.102 | 0.026 | 0.011 | 0.635 |
| Apnea Hypopnea Index (AHI/hour) | 0.833 | 0.084 | 0.481 | 0.348 |
| Wake (min) | 0.002 | 0.624 | 0.049 | 0.167 |
| N1 (min) | 0.083 | <.001 | 0.503 | 0.005<br>F<M |
| N2 (min) | 0.004 | 0.077 | 0.999 | 0.180 |
| N3 (min) | 0.050 | 0.449 | 0.646 | 0.499 |
| REM (min) | <.001 | 0.194 | 0.562 | 0.604 |
| N1 (% TST) | 0.023 | <.001 | 0.583 | 0.004<br>F<M |
| N2 (% TST) | 0.192 | 0.026 | 0.37 | 0.024<br>F>M |
| N3 (% TST) | 0.015 | 0.479 | 0.776 | 0.586 |
| REM (% TST) | <.001 | 0.256 | 0.692 | 0.601 |
| **Pain Metrics** |  |  |  |  |
| *Spontaneous Pain Intensity (0-10)* |  |  |  |  |
| HPT (°C) | 0.272 | 0.057 | 0.228 | 0.620 |
| PPT – Finger (kPa) | 0.001 | 0.008 | 0.909 | 0.114 |
| PPT – Trapezius (kPa) | 0.378 | 0.251 | 0.582 | 0.299 |
| CPT (sec) | 0.406 | 0.400 | 0.447 | 0.982 |
| CPM – lab-specific protocol (AUC) | 0.171 | 0.578 | 0.025 | 0.116 |
| *CPM – standard protocol (unit)* |  |  |  |  |
| TS at standard temp.(AUC) | 0.05 | 0.706 | 0.659 | 0.966 |
| TS at highest tolerable temp. (AUC) | 0.159 | 0.476 | 0.474 | 0.984 |

